# Longitudinal Cardiac Progression Prediction From ICU Records: Comparing Sequence Models and Temporal Feature Gradient Boosting

**DOI:** 10.64898/2026.12.22.26371207

**Authors:** H M Akshay, Hemanth Kumar K, Shreya Gopalakrishna, Venkat Baba Yemineni, Padmasree N

## Abstract

Cardiovascular deterioration is a longitudinal process, yet many predictive models summarize a patient with a single encounter. We study binary prediction of worsening cardiac progression from chronologically ordered intensive-care unit (ICU) stays in MIMIC-IV and ask whether gradient boosting on engineered temporal descriptors predicts progression more effectively than sequence models (BiLSTM with attention, BiGRU, Transformer) under rigorous evaluation. In the original experiments on MIMIC-IV 2.1, each sample is a six-stay window with 59 features per stay; worsening is a Cardiac Severity Index (CSI) increase above 10% at the next ICU stay, with in-hospital mortality substituted when no next stay exists. On 5,289 held-out windows (16.9% positive), a calibrated soft-voting ensemble of HistGradientBoosting, LightGBM, and XGBoost reached ROC-AUC 0.9462 and F1 0.7334. Sequence models with the same calibration and validation-threshold policy reached ROC-AUC 0.868–0.886 and F1 0.588–0.605. A code-level audit, informed by a companion leakage study, shows that this protocol cannot answer the question. The mortality substitution labels every window ending at a patient’s final stay, so CSI labels arise only for patients with at least seven ICU stays. Features summarize entire stays and admissions, windows were split at the sample level, and the reported ensemble was chosen on the test set. Those results are therefore internal and likely optimistic. We then evaluated a patient-disjoint, prediction-time-bounded protocol on MIMIC-IV 3.1, fixed in a version-controlled analysis plan before any model was trained. Its primary endpoint is CSI change between consecutive ICU stays, analyzed on the 12,882 transitions in which troponin T and NT-proBNP had the same measurement status in both stays (49.6% worsening). In the pre-specified comparison of the gradient-boosting and sequence models selected on validation (Soft vote and BiLSTM-attention), temporal feature gradient boosting outperformed the sequence models in both AUROC and AUPRC (paired test-set differences 0.042 (0.027–0.058) in AUROC and 0.048 (0.030–0.068) in AUPRC). A gradient-boosting model given only the final stay performed about as well as the full model, so the advantage did not depend on the temporal descriptors. The study is retrospective and not intended for clinical use.

## 1 Introduction

Cardiovascular diseases remain a leading cause of global mortality and disability (Roth et al., 2020).^1^ In critical care, deterioration is rarely instantaneous: vital signs, cardiac biomarkers, and metabolic laboratories evolve across successive intensive-care unit (ICU) encounters. Models that encode only a single snapshot can miss the direction, speed, and instability of that evolution. Longitudinal electronic health records (EHRs) therefore motivate progression-oriented prediction rather than static disease classification (Choi et al., 2016b; Harutyunyan et al., 2019; Rajkomar et al., 2018).

Prior clinical machine-learning work has achieved strong results for mortality, decompensation, phenotype labeling, and next-visit code prediction using recurrent and attention-based architectures (Harutyunyan et al., 2019; Choi et al., 2016b;a; Lipton et al., 2016). Parallel work shows that gradient-boosted trees remain competitive for structured clinical features (Chen & Guestrin, 2016; Ke et al., 2017; Grinsztajn et al., 2022). What remains less clear for short ICU trajectories is whether end-to-end sequence models automatically learn the clinically relevant temporal structure, or whether making change, variability, and acceleration explicit yields a better precision–recall tradeoff under class imbalance. This paper addresses the following research question:

> *Can temporal feature engineering combined with gradient-boosting models predict longitudinal cardiac progression from ICU records more effectively than sequence-based deep-learning models, under a scientifically rigorous evaluation protocol?*

Answering it requires more than a favorable test-set number. Retrospective EHR prediction is vulnerable to data leakage—information that would not be available at the moment of prediction, or that comes from the evaluation data, entering model development (Kaufman et al., 2012; Kapoor & Narayanan, 2023). Longitudinal multi-stay data are especially exposed, because several samples from the same patient can fall into both training and test sets (Rosenblatt et al., 2024). Leakage can also distort comparisons between model families: in a companion study on open ICU data, leakage enlarged the apparent advantage of a flexible learner over a simpler one (Akshay et al., 2026). A comparison of model families is therefore only as credible as the evaluation protocol behind it.

We address the research question on cardiac cohorts derived from MIMIC-IV (Johnson et al., 2023; 2022; 2024). We report every stored evaluation of the original experiments on MIMIC-IV 2.1 and describe the protocol under which they were obtained. We then audit that protocol at the level of the code, and evaluate a corrected protocol, fixed before any model was trained, on MIMIC-IV 3.1. The contributions are:

1. a formulation of binary cardiac progression prediction over six-stay ICU windows with 59 features per stay and a CSI-based worsening label, together with an exact statement of how the label is assigned in the original implementation, including its mortality fallback;
2. a dual-track comparison of BiLSTM-attention, BiGRU, and Transformer sequence classifiers against HistGradientBoosting, LightGBM, XGBoost, and ensembles trained on explicit temporal descriptors, reported in full, including evaluations omitted from the original report of these experiments, with approximate uncertainty intervals;
3. a code-level audit of the evaluation pipeline that classifies each leakage-sensitive step as verified, violated, unknown, or not applicable, with the evidence for each; and
4. a pre-specified, patient-disjoint evaluation protocol, whose primary endpoint is CSI change between consecutive ICU stays with mortality analyzed separately, and its evaluation on MIMIC-IV 3.1 with repeated seeds, patient-clustered bootstrap intervals, and ablations that test whether the temporal descriptors are what makes the difference.

## 2 Related Work

### Cardiovascular Risk and Progression Modeling

Classical cardiovascular risk tools emphasize long-horizon population risk using sparse baseline covariates. More recent EHR studies model recurrent heart-failure trajectories and comorbidity-conditioned progression with recurrent networks (Lu et al., 2021). ECG-centric deep models such as SCN-Deep BiLSTM capture spatial–temporal waveform patterns for heart-disease prediction (Pandey et al., 2025), while deep classifiers with SHAP explanations have been applied to heart-attack risk on comparatively static tabular inputs (Dritsas & Trigka, 2024). Those settings differ from short, high-resolution ICU stay sequences with a physiology-derived severity change label.

### Machine Learning on Electronic Health Records

Public critical-care databases, especially MIMIC and the broader PhysioNet ecosystem, have enabled reproducible clinical machine learning (Johnson et al., 2023; Goldberger et al., 2000; Harutyunyan et al., 2019; Shickel et al., 2018). Benchmark tasks commonly include in-hospital mortality, physiologic decompensation, length of stay, and phenotype classification (Harutyunyan et al., 2019). Large-scale EHR deep learning further shows that sequential clinical events can support scalable prediction (Rajkomar et al., 2018). Benchmarking work across several ICU databases has also shown that cohort definition and preprocessing can influence reported performance as much as the choice of model (van de Water et al., 2024). These efforts demonstrate the value of longitudinal physiologic time series, but they do not define cardiac progression as a CSI transition between successive ICU stays.

### Temporal and Sequential Clinical Modeling

Recurrent models such as Doctor AI predict subsequent diagnoses and medications from visit histories (Choi et al., 2016b). Attention mechanisms, including RETAIN, improve interpretability by highlighting influential visits and codes (Choi et al., 2016a). LSTM architectures for clinical time series established early evidence that sequential deep models can learn diagnostic structure from irregular physiologic streams (Lipton et al., 2016). Transformer self-attention further removed recurrence as a requirement for sequence transduction (Vaswani et al., 2017). Recent longitudinal work applies Transformers to heart-failure detection from in-patient EHR trajectories (Drozdov et al., 2024), evolving health trajectories (Moen et al., 2025), outcome-guided deep temporal clustering of progression subtypes (Wang et al., 2024), and explainable early chronic-disease prediction from longitudinal EHRs (Zangana & Sulaiman, 2026). These methods suit longer code or multi-year sequences. Whether their capacity is needed for six-step ICU trajectories with dense numeric features is the empirical question addressed here.

### Gradient Boosting for Structured Clinical Prediction

XGBoost and LightGBM are widely used for nonlinear tabular prediction because they capture feature interactions efficiently and train quickly relative to deep models (Chen & Guestrin, 2016; Ke et al., 2017). Tree ensembles also remain strong relative to deep learning on medium-sized tabular data in general (Grinsztajn et al., 2022), so an advantage of boosting in a new setting is plausible but must be shown under a fair protocol. In clinical settings boosting is often paired with hand-crafted aggregates and mature scientific Python tooling (Pedregosa et al., 2011). Our temporal-feature track follows that tradition: we do not propose a new boosting algorithm, but evaluate whether descriptors of trajectory shape make short-sequence progression prediction more amenable to calibrated tree ensembles (Niculescu-Mizil & Caruana, 2005).

### Evaluation Integrity and Data Leakage

Leakage is a leading cause of irreproducible results in machine-learning-based science (Kapoor & Narayanan, 2023). In clinical prediction it arises from predictor definitions (information recorded after the prediction time, or variables derived from the outcome), from data preparation performed before the data are split, and from evaluation practices that reuse the test data (Kaufman et al., 2012). Same-admission diagnosis codes, for example, leak the outcome into inpatient mortality models (Ramadan et al., 2025). Repeated subjects across folds inflated performance markedly in neuroimaging (Rosenblatt et al., 2024). Reporting and appraisal guidance for clinical prediction models (TRIPOD+AI and PROBAST+AI) asks authors to state the prediction time, the handling of data from the same individual, and how models and thresholds were selected (Collins et al., 2024; Moons et al., 2025). Calibration should be assessed with the same rigor as discrimination (Van Calster et al., 2019).

A companion methodological study by the same authors (Akshay et al., 2026) quantified ten leakage mechanisms for in-hospital mortality prediction on the open PhysioNet/Computing in Cardiology Challenge 2012 data. It found three effects relevant here. Look-ahead into data recorded after the prediction time and an outcome-derived predictor (hospital length of stay) inflated discrimination. The outcome-derived predictor inflated gradient boosting but not logistic regression. Leakage enlarged the apparent advantage of the flexible model over the simpler one. That study could not examine leakage through repeated stays of the same patient, which is central to longitudinal data. Its estimates concern a different task, dataset, and set of models. We use them only to motivate the audit in Section 5, not as numerical corrections to the present results.

### Research gap

Prior work establishes strong ECG and static cardiac classifiers (Pandey et al., 2025; Dritsas & Trigka, 2024), longitudinal Transformer EHR models (Drozdov et al., 2024; Moen et al., 2025; Zangana & Sulaiman, 2026), temporal clustering of progression patterns (Wang et al., 2024), and mature MIMIC resources (Johnson et al., 2023). Fewer studies directly ask, under a fixed short ICU trajectory length (*L* = 6), a CSI-based cardiac progression label, and approximately 17% class imbalance, whether explicit temporal descriptors plus calibrated boosting outperform end-to-end sequence learners. Fewer still ask it under patient-disjoint, prediction-time-bounded evaluation. That dual-track comparison, and the evaluation protocol required to make it credible, is the gap addressed by this paper. Table 6 (Appendix A) summarizes representative related works and their limitations relative to the present task.

## 3 Problem Formulation

Let patient *i* contribute *T*_*i*_ ICU stays ordered by admission time, with feature vectors

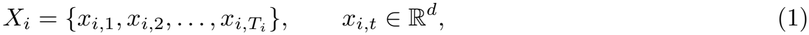

where *d* = 59. Samples are windows of *L* = 6 consecutive stays. If *T*_*i*_ ≥ 6, one window ends at each stay *t* = 6, …, *T*_*i*_ (stride one). If *T*_*i*_ *<* 6, a single window ends at the final stay *t* = *T*_*i*_ and is left-padded by repeating *x*_*i*,1_. For the window ending at stay *t*, the label is

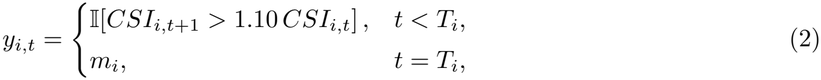

where *m*_*i*_ is the in-hospital death flag of the admission that contains stay *T*_*i*_. Thus *y* = 1 denotes worsening under a heterogeneous operational definition: CSI increase for transitions to a later stay and in-hospital mortality for the final stay.

Two consequences of this construction are central to interpreting the results:

- *Label composition*. Every patient contributes exactly one window that ends at the final stay, and that window carries the mortality label. For a patient with *T*_*i*_≤ 6 it is the only window. CSI labels therefore arise only for patients with *T*_*i*_ ≥7, who contribute *T*_*i*_ −6 CSI-labelled windows each. The proportion of CSI-labelled windows was not recorded in the logged run (Section 5).
- *Prediction time*. The implementation does not define a prediction time. For CSI-labelled windows the outcome concerns the next stay. For mortality-labelled windows, the outcome occurs during or after the final stay, whose features are aggregated up to its end.

The learning task is to estimate *p*(*y* = 1 | *X*) and choose a decision threshold on validation data.

## 4 Materials and Methods

This section describes the original protocol *as implemented*. Where the implementation differs from the description in the original report of these experiments, the implementation is described and the discrepancy is listed in Section 5.

### 4.1 Dataset and Cohort Construction

Experiments use the deidentified MIMIC-IV version 2.1 hospital and ICU modules (Johnson et al., 2023; 2022; Goldberger et al., 2000): `patients, admissions, diagnoses_icd, icustays, chartevents`, and `labevents`. Access to MIMIC-IV requires PhysioNet credentialing and a signed data-use agreement. How the copy of MIMIC-IV 2.1 analyzed in these experiments was obtained is not recorded. The corrected protocol of Section 7 uses MIMIC-IV 3.1 (Johnson et al., 2024), downloaded from PhysioNet by the first author under credentialed access and a signed data-use agreement.

Cardiac diagnoses are identified by ICD-9 prefixes 410–414, 428, 426–427, 425, 394–397, 424, 402, 404, 415–417, and 429, and ICD-10 prefixes I21–I25, I50, I44–I49, I42, I34–I37, I11, I13, I26, I27, and I51. An ICU stay is included if it belongs to an admission with a cardiac code, or if the patient has a cardiac code in *any* admission, including admissions after the stay. No further exclusion criteria are applied. Age is `patients.anchor_age` clipped to 18–120 years, so it is constant across a patient’s stays.

As recorded in the project documentation, the full run identified 66,841 cardiac subjects, 157,019 cardiac admissions, and 52,130 cardiac ICU stays before window construction; the build log was not retained. The model-ready data contained 35,256 windows (Table 7). The number of patients, the distribution of stays per patient, and the patient flow from stays to windows were not recorded.

### 4.2 Feature Extraction and Preprocessing

Vital signs are read from `chartevents` and summarized over the *entire* ICU stay (mean and standard deviation), without a time window. Laboratory values are read from labevents and summarized over the *entire* hospital admission (mean with standard deviation or maximum), including measurements after ICU discharge. Laboratory values, but not vital signs, are clipped to plausibility ranges; temperatures below 50 are treated as Celsius and converted.

Appendix B lists the extracted variables. Three of them are not what their names state (Table 9); prior-condition flags are computed over all admissions, including later ones; and two counts are derived from discharge codes, one of them simulated (Table 1, checks 4 and 14).

**Table 1:**
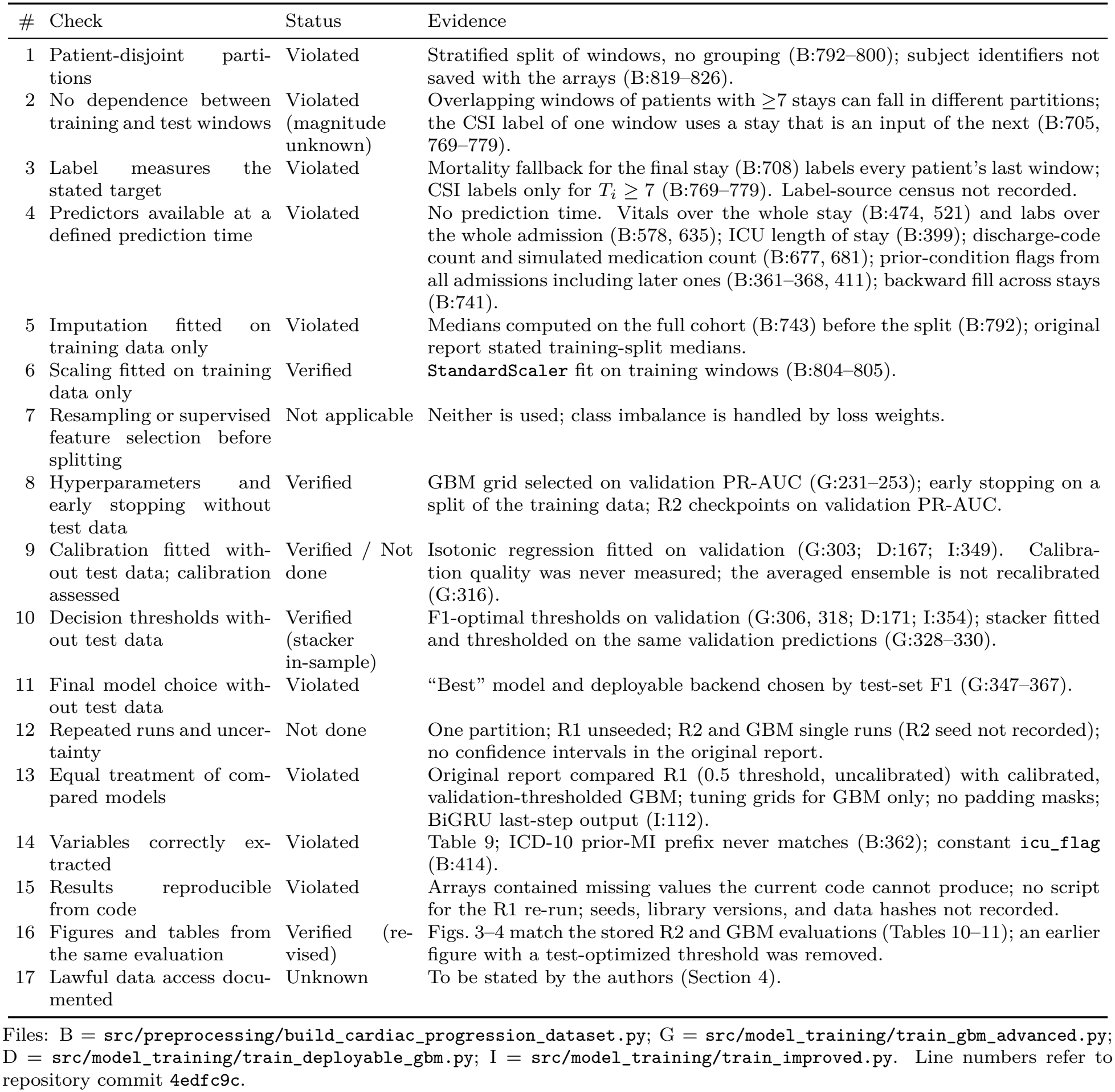
Evaluation-integrity audit of the original protocol, with code locations as file:line.

| # | Check | Status | Evidence |
|---|---|---|---|
| 1 | Patient-disjoint parti-tions | Violated | Stratified split of windows, no grouping (B:792–800); subject identifiers not saved with the arrays (B:819–826). |
| 2 | No dependence between training and test windows | Violated (magnitude unknown) | Overlapping windows of patients with ≥7 stays can fall in different partitions; the CSI label of one window uses a stay that is an input of the next (B:705, 769–779). |
| 3 | Label measures the stated target | Violated | Mortality fallback for the final stay (B:708) labels every patient’s last window; CSI labels only for *T<sub>i</sub>* ≥ 7 (B:769–779). Label-source census not recorded. |
| 4 | Predictors available at a defined prediction time | Violated | No prediction time. Vitals over the whole stay (B:474, 521) and labs over the whole admission (B:578, 635); ICU length of stay (B:399); discharge-code count and simulated medication count (B:677, 681); prior-condition flags from all admissions including later ones (B:361–368, 411); backward fill across stays (B:741). |
| 5 | Imputation fitted on training data only | Violated | Medians computed on the full cohort (B:743) before the split (B:792); original report stated training-split medians. |
| 6 | Scaling fitted on training data only | Verified | StandardScaler fit on training windows (B:804–805). |
| 7 | Resampling or supervised feature selection before splitting | Not applicable | Neither is used; class imbalance is handled by loss weights. |
| 8 | Hyperparameters and early stopping without test data | Verified | GBM grid selected on validation PR-AUC (G:231–253); early stopping on a split of the training data; R2 checkpoints on validation PR-AUC. |
| 9 | Calibration fitted with-out test data; calibration assessed | Verified / Not done | Isotonic regression fitted on validation (G:303; D:167; I:349). Calibra-tion quality was never measured; the averaged ensemble is not recalibrated (G:316). |
| 10 | Decision thresholds with-out test data | Verified (stacker in-sample) | F1-optimal thresholds on validation (G:306, 318; D:171; I:354); stacker fitted and thresholded on the same validation predictions (G:328–330). |
| 11 | Final model choice with-out test data | Violated | “Best” model and deployable backend chosen by test-set F1 (G:347–367). |
| 12 | Repeated runs and uncer-tainty | Not done | One partition; R1 unseeded; R2 and GBM single runs (R2 seed not recorded); no confidence intervals in the original report. |
| 13 | Equal treatment of com-pared models | Violated | Original report compared R1 (0.5 threshold, uncalibrated) with calibrated, validation-thresholded GBM; tuning grids for GBM only; no padding masks; BiGRU last-step output (I:112). |
| 14 | Variables correctly ex-tracted | Violated | Table 9; ICD-10 prior-MI prefix never matches (B:362); constant icu_flag (B:414). |
| 15 | Results reproducible from code | Violated | Arrays contained missing values the current code cannot produce; no script for the R1 re-run; seeds, library versions, and data hashes not recorded. |
| 16 | Figures and tables from the same evaluation | Verified (re-vised) | Figs. 3–4 match the stored R2 and GBM evaluations (Tables 10–11); an earlier figure with a test-optimized threshold was removed. |
| 17 | Lawful data access docu-mented | Unknown | To be stated by the authors (Section 4). |

Files: B = src/preprocessing/build\_cardiac\_progression\_dataset.py; G = src/model\_training/train\_gbm\_advanced.py; D = src/model\_training/train\_deployable\_gbm.py; I = src/model\_training/train\_improved.py. Line numbers refer to repository commit 4edfc9c.

**Table 2:**
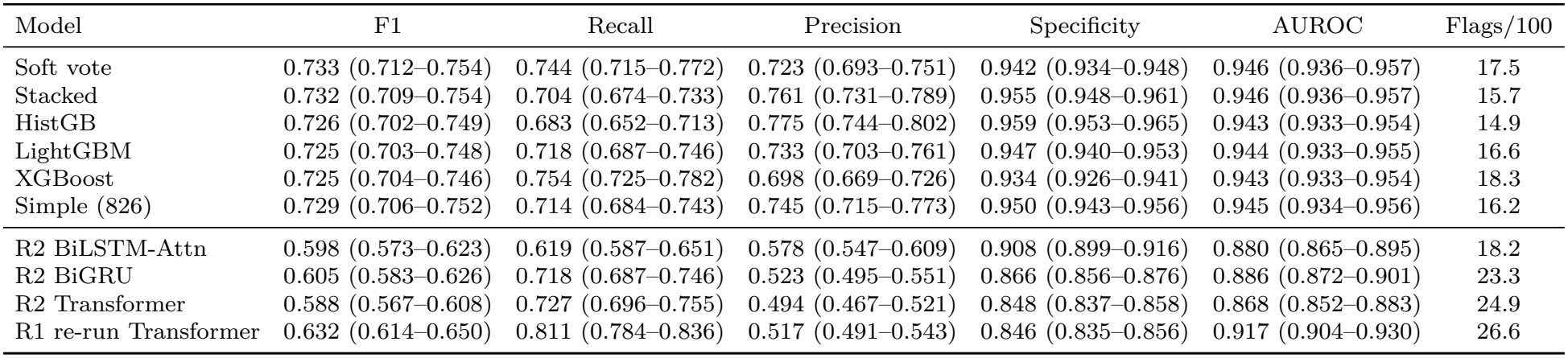
Approximate 95% intervals at the reported operating points, computed from stored confusion matrices (Section 4). Intervals assume independent windows and a fixed threshold; they do not account for window overlap or model selection and do not support paired comparisons.

**Table 3:**
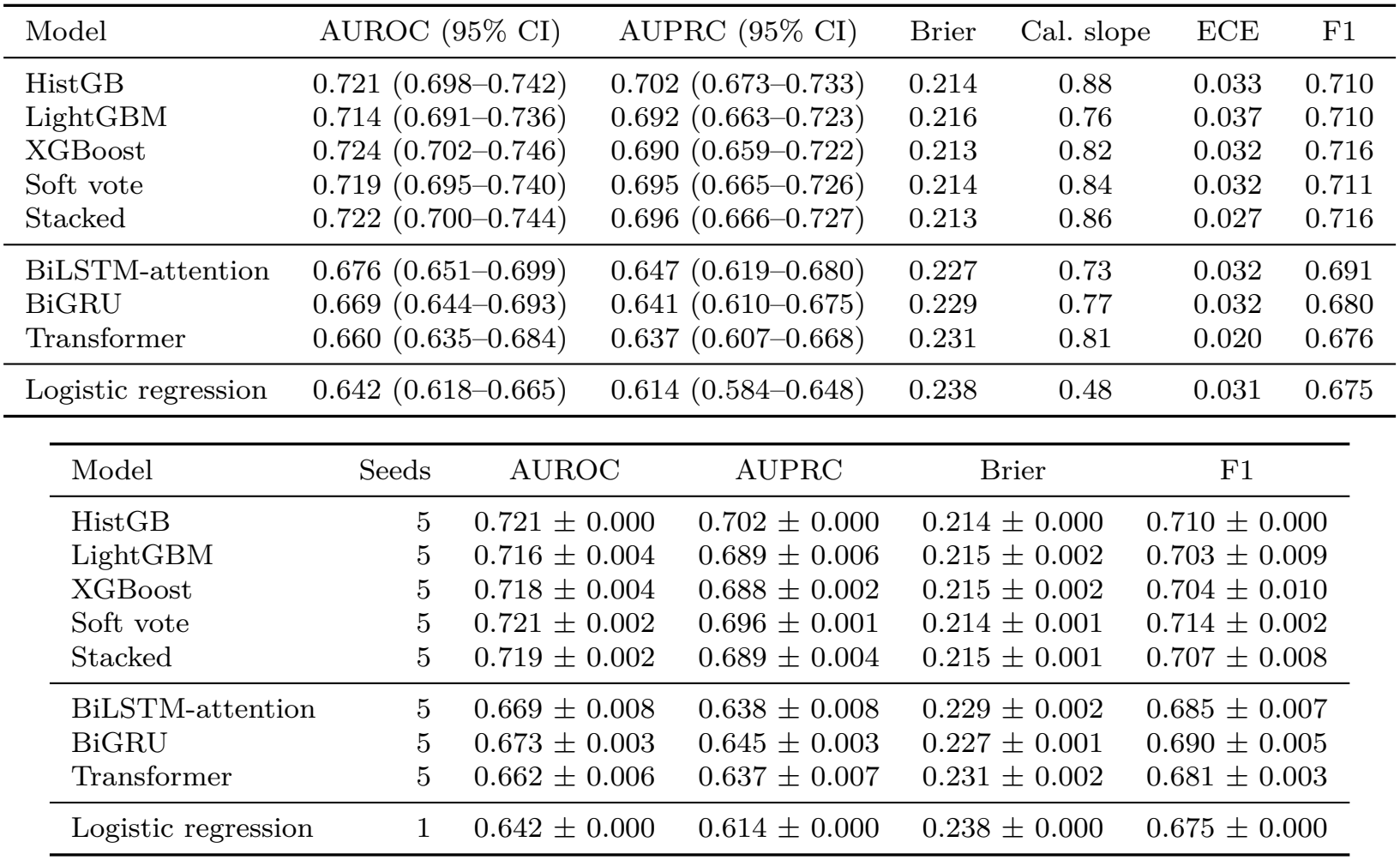
Test performance on the primary analysis, random patient-level split: first seed with patient-clustered bootstrap 95% intervals (top), and mean ± standard deviation over seeds (bottom).

| Model | AUROC (95% CI) | AUPRC (95% CI) | Brier | Cal. slope | ECE | F1 |
|---|---|---|---|---|---|---|
| HistGB | 0.721 (0.698–0.742) | 0.702 (0.673–0.733) | 0.214 | 0.88 | 0.033 | 0.710 |
| LightGBM | 0.714 (0.691–0.736) | 0.692 (0.663–0.723) | 0.216 | 0.76 | 0.037 | 0.710 |
| XGBoost | 0.724 (0.702–0.746) | 0.690 (0.659–0.722) | 0.213 | 0.82 | 0.032 | 0.716 |
| Soft vote | 0.719 (0.695–0.740) | 0.695 (0.665–0.726) | 0.214 | 0.84 | 0.032 | 0.711 |
| Stacked | 0.722 (0.700–0.744) | 0.696 (0.666–0.727) | 0.213 | 0.86 | 0.027 | 0.716 |
| BiLSTM-attention | 0.676 (0.651–0.699) | 0.647 (0.619–0.680) | 0.227 | 0.73 | 0.032 | 0.691 |
| BiGRU | 0.669 (0.644–0.693) | 0.641 (0.610–0.675) | 0.229 | 0.77 | 0.032 | 0.680 |
| Transformer | 0.660 (0.635–0.684) | 0.637 (0.607–0.668) | 0.231 | 0.81 | 0.020 | 0.676 |
| Logistic regression | 0.642 (0.618–0.665) | 0.614 (0.584–0.648) | 0.238 | 0.48 | 0.031 | 0.675 |
| Model | Seeds | AUROC | AUPRC | Brier | F1 |  |
| HistGB | 5 | 0.721 ± 0.000 | 0.702 ± 0.000 | 0.214 ± 0.000 | 0.710 ± 0.000 |  |
| LightGBM | 5 | 0.716 ± 0.004 | 0.689 ± 0.006 | 0.215 ± 0.002 | 0.703 ± 0.009 |  |
| XGBoost | 5 | 0.718 ± 0.004 | 0.688 ± 0.002 | 0.215 ± 0.002 | 0.704 ± 0.010 |  |
| Soft vote | 5 | 0.721 ± 0.002 | 0.696 ± 0.001 | 0.214 ± 0.001 | 0.714 ± 0.002 |  |
| Stacked | 5 | 0.719 ± 0.002 | 0.689 ± 0.004 | 0.215 ± 0.001 | 0.707 ± 0.008 |  |
| BiLSTM-attention | 5 | 0.669 ± 0.008 | 0.638 ± 0.008 | 0.229 ± 0.002 | 0.685 ± 0.007 |  |
| BiGRU | 5 | 0.673 ± 0.003 | 0.645 ± 0.003 | 0.227 ± 0.001 | 0.690 ± 0.005 |  |
| Transformer | 5 | 0.662 ± 0.006 | 0.637 ± 0.007 | 0.231 ± 0.002 | 0.681 ± 0.003 |  |
| Logistic regression | 1 | 0.642 ± 0.000 | 0.614 ± 0.000 | 0.238 ± 0.000 | 0.675 ± 0.000 |  |

**Table 4:** Paired test-set comparisons (gradient boosting minus comparator).

| Comparison | Metric | Difference (95% CI) | Bootstrap *p* |
|---|---|---|---|
| Primary: Soft vote − BiLSTM-attention | AUROC | 0.042 (0.027–0.058) | <0.002 |
|  | AUPRC | 0.048 (0.030–0.068) | <0.002 |
|  | Brier score | −0.012 (−0.018–−0.007) | <0.002 |
|  | F1 | 0.020 (0.005–0.034) | 0.014 |
| Exploratory: Soft vote − logistic regression | AUROC | 0.077 (0.057–0.098) | <0.002 |
|  | AUPRC | 0.081 (0.058–0.105) | <0.002 |
|  | Brier score | −0.024 (−0.031–−0.017) | <0.002 |
|  | F1 | 0.036 (0.019–0.052) | <0.002 |
| Sensitivity, all transitions (n = 3,197): HistGB − Transformer | AUROC | 0.026 (0.015–0.036) | <0.002 |
|  | AUPRC | 0.029 (0.014–0.044) | <0.002 |
|  | Brier score | −0.010 (−0.015–−0.006) | <0.002 |
|  | F1 | 0.015 (0.005–0.024) | 0.002 |

Each model was chosen by validation AUPRC within its family; differences are gradient boosting minus comparator, so a negative Brier difference favours gradient boosting. Paired patient-clustered bootstrap on the test split. Primary and exploratory rows: transitions with the same troponin T and NT-proBNP status in both stays.

**Table 5:** Ablations of the gradient-boosting track and the subset with at least two real stays (top), and sensitivity analyses (bottom); test partition.

| Model | Test samples | Features | AUROC (95% CI) | AUPRC (95% CI) |
|---|---|---|---|---|
| HistGB | 1,906 | 1174 | 0.721 (0.698–0.742) | 0.702 (0.673–0.733) |
| HistGB, final stay only | 1,906 | 98 | 0.714 (0.692–0.736) | 0.692 (0.663–0.725) |
| HistGB, flattened sequence only | 1,906 | 589 | 0.716 (0.693–0.738) | 0.692 (0.663–0.724) |
| HistGB, temporal descriptors only | 1,906 | 684 | 0.720 (0.697–0.741) | 0.693 (0.663–0.723) |
| Logistic regression | 1,906 | – | 0.642 (0.618–0.665) | 0.614 (0.584–0.648) |
| Soft vote (≥2 real stays) | 980 | – | 0.705 | 0.648 |
| BiLSTM-attention (≥2 real stays) | 980 | – | 0.668 | 0.613 |
| The last rows evaluate the compared models on windows with at least two real stays, where change can be observed. |  |  |  |  |
| Analysis (HistGB) | Test samples | Worsening | AUROC (95% CI) | AUPRC (95% CI) |
| Primary analysis (CSI ratio 1.10) | 1,906 | 969 | 0.721 (0.698–0.742) | 0.702 (0.673–0.733) |
| Current-stay CSI > 0 | 1,786 | 873 | 0.705 (0.681–0.728) | 0.655 (0.624–0.687) |
| Next stay within 365 days | 1,518 | 760 | 0.710 (0.685–0.733) | 0.667 (0.637–0.701) |
| CSI ratio 1.05 | 1,906 | 1,029 | 0.707 (0.685–0.730) | 0.715 (0.686–0.743) |
| CSI ratio 1.20 | 1,906 | 854 | 0.749 (0.728–0.770) | 0.674 (0.643–0.706) |
| All transitions, any marker status | 3,197 | 1,583 | 0.775 (0.760–0.789) | 0.737 (0.717–0.760) |

**Table 6:** Comparison of related work versus the present short-sequence ICU cardiac progression task.

| Work | Method | Data focus | Strength | Limitation relative to our task |
|---|---|---|---|---|
| Pandey et al. (2025) | SCN-Deep BiL-STM | ECG waveforms | Spatial–temporal ECG feature learning | Requires ECG signals; not ICU stay progression |
| Dritsas & Trigka (2024) | DL + SHAP | Heart-attack tabu-lar risk | Strong accuracy with local explanations | Largely static inputs; lim-ited trajectory modeling |
| Drozdov et al. (2024) | Transformer | Longitudinal in-patient EHR / HF | Captures temporal HF dynamics | Different label/task; heav-ier data needs |
| Johnson et al. (2023) | Dataset release | MIMIC-IV hospi-tal/ICU EHR | Enables reproducible critical-care ML | Resource paper, not a pro-gression predictor |
| Moen et al. (2025) | Evolve Trans-former | Longitudinal health trajectories | Models evolving multi-visit trajectories | Not CSI-based short ICU cardiac progression |
| Wang et al. (2024) | OG-DTC cluster-ing | Longitudinal dis-ease progression | Outcome-guided tem-poral subtypes | Clustering focus; limited bedside deployment form |
| Zangana & Sulaiman (2026) | Explainable Transformer | Longitudinal chronic-disease EHR | Temporal prediction with explainability | Chronic-disease setting; not 6-visit ICU CSI labeling |

**Table 7:** Model-ready windows by partition (sample-level split).

| Partition | Sequences | Worsening | Rate | NaN cells set to 0 |
|---|---|---|---|---|
| Training | 24,678 | 4,178 | 16.9% | 296,136 |
| Validation | 5,289 | 896 | 16.9% | 63,468 |
| Test | 5,289 | 896 | 16.9% | 63,468 |
| Total | 35,256 | 5,970 | 16.9% | 423,072 |

**Table 8:**
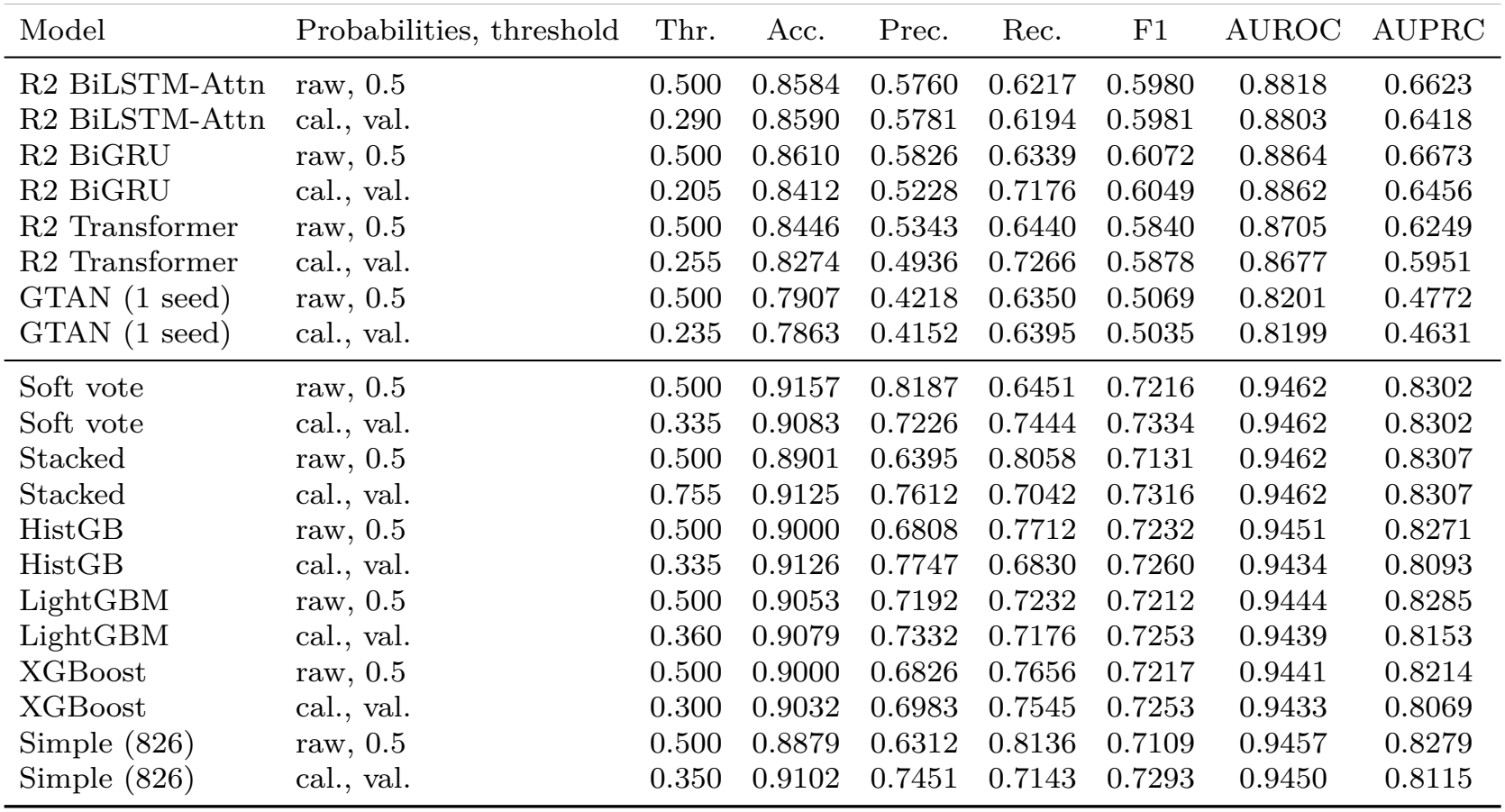
Every stored test-set evaluation (original protocol). “raw, 0.5”: uncalibrated probabilities at threshold 0.5; “cal., val.”: isotonic calibration and F1-optimal threshold, both fitted on validation.

| Model | Probabilities, threshold | Thr. | Acc. | Prec. | Rec. | F1 | AUROC | AUPRC |
|---|---|---|---|---|---|---|---|---|
| R2 BiLSTM-Attn | raw, 0.5 | 0.500 | 0.8584 | 0.5760 | 0.6217 | 0.5980 | 0.8818 | 0.6623 |
| R2 BiLSTM-Attn | cal., val. | 0.290 | 0.8590 | 0.5781 | 0.6194 | 0.5981 | 0.8803 | 0.6418 |
| R2 BiGRU | raw, 0.5 | 0.500 | 0.8610 | 0.5826 | 0.6339 | 0.6072 | 0.8864 | 0.6673 |
| R2 BiGRU | cal., val. | 0.205 | 0.8412 | 0.5228 | 0.7176 | 0.6049 | 0.8862 | 0.6456 |
| R2 Transformer | raw, 0.5 | 0.500 | 0.8446 | 0.5343 | 0.6440 | 0.5840 | 0.8705 | 0.6249 |
| R2 Transformer | cal., val. | 0.255 | 0.8274 | 0.4936 | 0.7266 | 0.5878 | 0.8677 | 0.5951 |
| GTAN (1 seed) | raw, 0.5 | 0.500 | 0.7907 | 0.4218 | 0.6350 | 0.5069 | 0.8201 | 0.4772 |
| GTAN (1 seed) | cal., val. | 0.235 | 0.7863 | 0.4152 | 0.6395 | 0.5035 | 0.8199 | 0.4631 |
| Soft vote | raw, 0.5 | 0.500 | 0.9157 | 0.8187 | 0.6451 | 0.7216 | 0.9462 | 0.8302 |
| Soft vote | cal., val. | 0.335 | 0.9083 | 0.7226 | 0.7444 | 0.7334 | 0.9462 | 0.8302 |
| Stacked | raw, 0.5 | 0.500 | 0.8901 | 0.6395 | 0.8058 | 0.7131 | 0.9462 | 0.8307 |
| Stacked | cal., val. | 0.755 | 0.9125 | 0.7612 | 0.7042 | 0.7316 | 0.9462 | 0.8307 |
| HistGB | raw, 0.5 | 0.500 | 0.9000 | 0.6808 | 0.7712 | 0.7232 | 0.9451 | 0.8271 |
| HistGB | cal., val. | 0.335 | 0.9126 | 0.7747 | 0.6830 | 0.7260 | 0.9434 | 0.8093 |
| LightGBM | raw, 0.5 | 0.500 | 0.9053 | 0.7192 | 0.7232 | 0.7212 | 0.9444 | 0.8285 |
| LightGBM | cal., val. | 0.360 | 0.9079 | 0.7332 | 0.7176 | 0.7253 | 0.9439 | 0.8153 |
| XGBoost | raw, 0.5 | 0.500 | 0.9000 | 0.6826 | 0.7656 | 0.7217 | 0.9441 | 0.8214 |
| XGBoost | cal., val. | 0.300 | 0.9032 | 0.6983 | 0.7545 | 0.7253 | 0.9433 | 0.8069 |
| Simple (826) | raw, 0.5 | 0.500 | 0.8879 | 0.6312 | 0.8136 | 0.7109 | 0.9457 | 0.8279 |
| Simple (826) | cal., val. | 0.350 | 0.9102 | 0.7451 | 0.7143 | 0.7293 | 0.9450 | 0.8115 |

**Table 9:** Item identifiers of three extracted variables, checked against the MIMIC-IV Clinical Database Demo v2.2 dictionaries (d_labitems, d_items). All other vital-sign and laboratory identifiers matched their intended labels.

| Variable (as named) | Item IDs | Dictionary label | Assessment |
|---|---|---|---|
| BNP | 50816 | Oxygen (Blood Gas) | Not BNP; invalid |
| Troponin I | 52100, 51002 | Clot Time (Hematol-ogy); Troponin I | Mixes an unrelated analyte |
| Fingerstick glucose | 225664, 220621, 226537 | Glucose finger stick; Glucose (serum); Glu-cose (whole blood) | Not finger-stick only |

The resulting representation has 59 features per ICU stay. In the current code, missing values are forward- *and backward*-filled within each patient’s timeline. Remaining gaps are imputed with feature medians computed on the *full cohort before splitting* (not on the training split, as the original report stated), with zeros for residual non-finite values. A `StandardScaler` is fit on the training split only. The final tensor has shape (*N*, 6, 59).

The arrays used for every reported result were not produced by this code. Their recorded sanitization step replaced 296,136, 63,468, and 63,468 missing cells with zero in the training, validation, and test partitions (Table 7). That is exactly 12.0 cells per window in every partition, consistent with two of the 59 features being missing at all six positions in every window. The current code cannot emit missing values, so the arrays came from an earlier, unrecorded version of the pipeline.

### 4.3 Cardiac Severity Index and Label Semantics

CSI is a hand-engineered severity score assembled from abnormalities in heart rate, systolic blood pressure, troponin T, BNP or NT-proBNP, SpO_2_, creatinine, respiratory rate, and hemoglobin. Each component contributes a bounded non-negative increment (capped at 1.5–3 points depending on the variable), so a higher CSI indicates greater instantaneous severity. Missing components contribute zero, so a newly measured biomarker can raise CSI without any change in the patient. When *CSI*_*i,t*_ = 0, any positive *CSI*_*i,t*+1_ counts as worsening. Because the “BNP” input is item 50816, the NT-proBNP component is suppressed whenever that item is recorded. CSI is not a clinically adjudicated gold standard, so all progression claims in this paper refer to the operational CSI/mortality label of Section 3, not to chart-reviewed deterioration.

### 4.4 Sequence Construction and Data Splitting

Windows are constructed as in Section 3. They are partitioned 70%/15%/15% by stratified random splitting of *windows* with `random_state=42`. Patients are not grouped, and patient identifiers are not saved with the arrays, so patient overlap across partitions cannot be measured retrospectively. Patients with seven or more stays contribute overlapping windows that may fall into different partitions. The CSI label of the window ending at stay *t* depends on stay *t* + 1, which is an input of the next window. Imputation is fit before the split; scaling is fit on the training partition.

### 4.5 Sequence Models

Three neural classifiers—a two-layer BiLSTM with attention pooling, a two-layer BiGRU, and a three-layer Transformer encoder (Vaswani et al., 2017)—consume the raw (6× 59) sequence. No padding mask is used, so padded copies of the first stay are processed as real stays. Two training recipes produced the stored results: R1, evaluated with raw probabilities at threshold 0.5, and R2, with isotonic calibration and the F1-maximizing threshold chosen on validation, which is the same calibration and threshold policy as the boosting track. Appendix B gives the architectures and both recipes. A gated temporal attention network (GTAN) trained under the R2 policy is reported in Appendix C.

### 4.6 Temporal Feature Gradient Boosting

“Temporal gradient boosting” in this work denotes gradient boosting trained on temporally engineered tabular features; it is not a new boosting algorithm. Each standardized, padded (6 ×59) sequence is converted into a flat descriptor vector. The vector contains the flattened sequence together with per-feature summaries: first and last values, mean, standard deviation, minimum, maximum, median, interquartile range, range, delta, coefficient of variation, slope, half-split trend, consecutive-change velocity, second-difference acceleration, total variation, and position of the last value within the observed range. For a patient with one ICU stay all six positions are identical, so every descriptor of change is zero. A “simple” configuration (826 features) uses the flattened sequence with eight summaries and fixed HistGradientBoosting hyperparameters. The richer configuration feeds HistGradientBoosting, LightGBM, and XGBoost (Chen & Guestrin, 2016; Ke et al., 2017; Pedregosa et al., 2011).

For each backend, a small grid (12, 8, and 8 configurations) is searched and the configuration with the highest validation PR-AUC is kept. Early stopping uses a split carved from the training partition. Each selected model is calibrated with isotonic regression on validation predictions (Niculescu-Mizil & Caruana, 2005), and the F1-maximizing threshold on validation is frozen and applied to the test set. The soft-voting ensemble averages the three calibrated probabilities; its threshold (0.335) is re-tuned on validation, and the averaged output is not recalibrated. The stacked ensemble is a logistic regression fitted on the validation predictions, and its threshold is tuned on those same predictions. Appendix B gives the selected hyperparameters.

The script then compared the test-set F1 of the six variants and labelled the highest, the soft-voting ensemble, as the best model. The original report presented that model as its headline result. The deployable artifact saved by the same script is the single backend with the highest test-set F1, not the ensemble.

### 4.7 Evaluation Metrics and Uncertainty

Because positives comprise ≈16.9% of windows, accuracy alone is uninformative: always predicting “stable” gives 0.831. We report precision, recall (sensitivity), F1, ROC-AUC (tables: AUROC), and PR-AUC (average precision; tables: AUPRC) for the worsening class (Saito & Rehmsmeier, 2015; Davis & Goadrich, 2006). We also report specificity and the number of windows flagged per 100.

No repeated runs exist, and per-window predictions were retained only for some models, so we computed approximate 95% intervals from the stored confusion matrices and AUROCs. These are Wilson intervals for recall, precision, and specificity; a parametric bootstrap (20,000 draws, fixed class sizes) for F1; and the Hanley–McNeil standard error for AUROC. For the R1 re-run, confusion matrices were reconstructed from the reported precision and recall and accepted only if they reproduced the reported accuracy and F1. The intervals treat windows as independent and the threshold as fixed. They therefore ignore window overlap and selection uncertainty, and they cannot support paired comparisons. All numbers in Section 6 are generated from the stored result files by a script in the repository (Section 11).

## 5 Evaluation-Integrity Audit

Guided by the leakage taxonomies of Kaufman et al. (2012) and Kapoor & Narayanan (2023), and the mechanisms examined in Akshay et al. (2026), we audited each leakage-sensitive step of the original pipeline against its source code. Item identifiers were checked against the MIMIC-IV demo dictionaries. Table 1 lists each check as *verified* (the requirement is met), *violated, unknown* (it cannot be determined from the retained artifacts), *not done*, or *not applicable*.

Three violations bear directly on the research question. First, the label is a composite whose CSI component exists only for patients with at least seven ICU stays (check 3). In the openly available 100-patient MIMIC-IV demo subset, which is not the study cohort, no patient has more than five ICU stays and 74 have exactly one. The composite is therefore probably dominated by the mortality component, but its exact composition is unknown. Second, for mortality-labelled windows the inputs summarize the stay in which death may occur, its length, and the admission’s discharge diagnosis count (check 4). This is the look-ahead and outcome-derived-predictor pattern that inflated discrimination in Akshay et al. (2026). Third, windows rather than patients were split (checks 1–2), the leakage route through repeated stays that Akshay et al. (2026) could not study. None of these effects can be quantified without re-running the experiments.

## 6 Results Under the Original Protocol

All results in this section were obtained under the protocol of Section 4, with the violations listed in Table 1. They are internal, single-partition estimates for the composite label and are reported to document the original experiments, not as confirmatory evidence.

### 6.1 Partitions

Table 7 summarizes the partitions. The test set contained 896 worsening and 4,393 stable/improving windows.

### 6.2 Sequence Models

Table 10 reports the three stored evaluations of the sequence models. Under R1 at threshold 0.5, weighted loss produced high recall with precision near 0.5. Under R2, with validation calibration and thresholds, AUROC was 0.868–0.886 and F1 0.588–0.605. All three R2 models reached their best validation PR-AUC at epoch 2. Across the four stored test evaluations of the Transformer architecture (R1, R1 re-run, and R2 with raw and calibrated probabilities), AUROC ranged from 0.868 to 0.917. With a single seed per recipe, we cannot separate recipe effects from run-to-run variability.

**Table 10:** Sequence-model results on the held-out test set. AUPRC was not stored for R1.

| Model | Thr. | Acc. | Prec. | Rec. | F1 | AUROC | AUPRC |
|---|---|---|---|---|---|---|---|
| *R1, original run (no fixed seed)* |  |  |  |  |  |  |  |
| BiLSTM-Attn | 0.5 | 0.8134 | 0.4712 | 0.8304 | 0.6012 | 0.9021 | – |
| BiGRU | 0.5 | 0.8132 | 0.4712 | 0.8404 | 0.6038 | 0.9076 | – |
| Transformer | 0.5 | 0.8198 | 0.4814 | 0.8237 | 0.6077 | 0.9096 | – |
| *R1, re-run on the GBM arrays (no script or seed retained)* |  |  |  |  |  |  |  |
| BiLSTM-Attn | 0.5 | 0.8308 | 0.5003 | 0.8103 | 0.6187 | 0.9060 | – |
| BiGRU | 0.5 | 0.8211 | 0.4837 | 0.8259 | 0.6101 | 0.9099 | – |
| Transformer | 0.5 | 0.8399 | 0.5174 | 0.8114 | 0.6319 | 0.9168 | – |
| *R2, single seed; isotonic calibration and threshold on validation* |  |  |  |  |  |  |  |
| BiLSTM-Attn | 0.290 | 0.8590 | 0.5781 | 0.6194 | 0.5981 | 0.8803 | 0.6418 |
| BiGRU | 0.205 | 0.8412 | 0.5228 | 0.7176 | 0.6049 | 0.8862 | 0.6456 |
| Transformer | 0.255 | 0.8274 | 0.4936 | 0.7266 | 0.5878 | 0.8677 | 0.5951 |

### 6.3 Temporal Feature Gradient Boosting

Table 11 reports the calibrated boosting results at validation-selected thresholds. All six variants reached AUROC 0.943–0.946 and F1 0.725–0.733. Their approximate F1 intervals overlap almost completely (Table 2), so the ranking among them, including the choice of the soft-voting ensemble on the test set, is not supported by the data. The soft-voting ensemble reached precision 0.7226, recall 0.7444, and F1 0.7334 (95% interval 0.712–0.754), with AUROC 0.9462 (0.936–0.957).

**Table 11:** Temporal-feature gradient-boosting results on the held-out test set (isotonic calibration and threshold on validation). The “best” variant was chosen on this test set.

| Method | Thr. | Acc. | Prec. | Rec. | F1 | AUROC | AUPRC |
|---|---|---|---|---|---|---|---|
| Soft vote | 0.335 | 0.9083 | 0.7226 | 0.7444 | 0.7334 | 0.9462 | 0.8302 |
| Stacked | 0.755 | 0.9125 | 0.7612 | 0.7042 | 0.7316 | 0.9462 | 0.8307 |
| HistGB | 0.335 | 0.9126 | 0.7747 | 0.6830 | 0.7260 | 0.9434 | 0.8093 |
| LightGBM | 0.360 | 0.9079 | 0.7332 | 0.7176 | 0.7253 | 0.9439 | 0.8153 |
| XGBoost | 0.300 | 0.9032 | 0.6983 | 0.7545 | 0.7253 | 0.9433 | 0.8069 |
| Simple (826) | 0.350 | 0.9102 | 0.7451 | 0.7143 | 0.7293 | 0.9450 | 0.8115 |

### 6.4 Comparison of the Two Tracks

The size of the difference depends on which sequence-model evaluation is used. The like-for-like comparison is with R2, which shares the calibration and threshold policy. Against the R2 Transformer, the soft-voting ensemble was higher by 0.1456 in F1 and 0.0785 in AUROC. Against the R1 re-run Transformer, used as the baseline in the original report, the differences were 0.1015 and 0.0294. That comparison mixes a raw 0.5 threshold with a calibrated, validation-tuned one. It also rests on a run with no script or seed. In every stored evaluation the boosting track had the higher AUROC, and the higher AUPRC wherever AUPRC was stored. Its approximate AUROC intervals did not overlap those of the sequence models (Table 2). Within this protocol the direction of the difference is therefore consistent. Whether it persists without the violations of Table 1 is the open question. Fig. 3 shows the ROC and precision–recall curves of the models whose test probabilities were retained.

### 6.5 Operating Point and Prevalence

At threshold 0.335, the soft-voting ensemble’s test confusion matrix counted 4,137 true negatives, 667 true positives, 256 false positives, and 229 false negatives (Fig. 4). It flagged 17.5 windows per 100, with specificity 0.942. Precision depends on prevalence (Table 12): at the same sensitivity and specificity, it would fall to 0.402 at 5% prevalence. The F1-maximizing threshold treats false positives and false negatives as equally costly, which is a statistical convenience rather than a clinical choice.

**Table 12:** Precision (PPV), negative predictive value (NPV), and alert rate of the soft-voting ensemble’s operating point at other prevalences, holding its test sensitivity and specificity fixed.

| Prevalence | Precision (PPV) | NPV | Flags/100 |
|---|---|---|---|
| 2% | 0.207 | 0.994 | 7.2 |
| 5% | 0.402 | 0.986 | 9.3 |
| 10% | 0.587 | 0.971 | 12.7 |
| 16.9% (test set) | 0.723 | 0.948 | 17.5 |

### 6.6 Feature Importance

The original report showed gain importance from a separately trained LightGBM model, which is not one of the reported models; we no longer report it. Table 13 lists the stored permutation importances of the simple 826-feature HistGradientBoosting model, which is a reported model. They were computed on 1,500 validation windows as the drop in AUPRC over five repeats. 13 of the top 15 features are values of the *final* stay in the window, including its ICU length of stay. None is a descriptor of change (delta, slope, velocity, or acceleration). The ninth feature, days since the previous ICU stay at position *t*_1_, can differ from its padding value only when a window contains six real stays, which is close to the condition under which CSI labels arise. These patterns suggest, but do not establish, that the model relies on final-stay physiology and on features that reveal history length rather than on temporal change. These associations describe model behavior; they are not causal effects and should not be interpreted as treatment guidance.

**Table 13:** Top permutation importances (drop in validation AUPRC) of the simple 826-feature HistGradientBoosting model, as stored by the original run.

| # | Variable | Window position / descriptor | ΔAUPRC |
|---|---|---|---|
| 1 | SpO<sub>2</sub> (SD) | final stay (*t*<sub>5</sub>) | 0.0345 |
| 2 | Systolic BP (mean) | final stay (*t*<sub>5</sub>) | 0.0180 |
| 3 | Systolic BP (SD) | final stay (*t*<sub>5</sub>) | 0.0179 |
| 4 | Heart rate (SD) | final stay (*t*<sub>5</sub>) | 0.0170 |
| 5 | WBC (mean) | final stay (*t*<sub>5</sub>) | 0.0168 |
| 6 | Bicarbonate (mean) | final stay (*t*<sub>5</sub>) | 0.0117 |
| 7 | ICU length of stay | final stay (*t*<sub>5</sub>) | 0.0101 |
| 8 | SpO<sub>2</sub> (SD) | maximum over the six positions | 0.0075 |
| 9 | Days since previous ICU stay | position *t*<sub>1</sub> | 0.0069 |
| 10 | SpO<sub>2</sub> (mean) | final stay (*t*<sub>5</sub>) | 0.0066 |
| 11 | Mean BP (mean) | final stay (*t*<sub>5</sub>) | 0.0062 |
| 12 | Temperature (SD) | final stay (*t*<sub>5</sub>) | 0.0060 |
| 13 | BUN (mean) | final stay (*t*<sub>5</sub>) | 0.0044 |
| 14 | Respiratory rate (SD) | final stay (*t*<sub>5</sub>) | 0.0037 |
| 15 | Diastolic BP (mean) | final stay (*t*<sub>5</sub>) | 0.0035 |

## 7 Corrected Evaluation Protocol

The following protocol keeps the task, cohort source, models, and research question of this paper. It adopts the safeguards whose absence is recorded in Table 1, several of which follow the recommendations of Akshay et al. (2026). It was fixed in a version-controlled analysis plan (`configs/progression_config.json, tagged progression-plan-v1`) after the cohort census and before any model was trained on MIMIC-IV 3.1. Section 8 reports its results. Item P11 and the sensitivity analysis with the original composite were not run.

P1 *Data access*. Obtain MIMIC-IV from PhysioNet under credentialed access; record the version, DOI, and file checksums. MIMIC-IV 3.1 (DOI 10.13026/kpb9-mt58) was used; all eight required tables matched PhysioNet’s published checksums.
P2 *Endpoints and windows*. Construct a window ending at *every* stay of a patient, left-padded to six positions with a padding mask. Each stay’s CSI is computed only from measurements charted during that stay. Before modelling, report a census of patients, stays per patient, transitions, terminal windows, real versus padded positions, and the time between consecutive stays.
  - *Primary endpoint (cardiac progression):* windows ending at a stay *t* that has a successor, labelled I[*CSI*_*i,t*+1_ *>* 1.10 *CSI*_*i,t*_]. This is the transition case of Eq. (2), applied to every transition instead of only those of patients with seven or more stays. Because the CSI scores an unmeasured component as zero, a label can change merely because troponin T or NT-proBNP was measured in only one of the two stays; the primary analysis therefore uses the transitions in which each of these markers was measured in both stays or in neither. The research question is answered on this endpoint and population.
  - *Secondary endpoint:* in-hospital mortality predicted 24 h after admission to every eligible stay lasting at least 24 h, with that stay’s measurements restricted to its first 24 h; analyzed separately, never pooled with the primary endpoint. It is not restricted to final stays, as the original windowing was, because whether a stay is the last one is unknown when the prediction is made.
  - *Sensitivity analyses:* the original composite with the original windowing, which links the new results to Section 6; the primary comparison on all transitions, whatever the measurement status of the markers; CSI thresholds of 5% and 20%; exclusion of transitions with *CSI*_*i,t*_ = 0; and transitions whose next stay begins within 365 days.
  The restriction by measurement status was decided after the cohort census of the corrected run and before any model was trained on it, because the census showed that, where a marker was measured in only one of the two stays, the label largely followed which stay that was (Table 14). The primary endpoint conditions on a later ICU stay, and its primary analysis on the markers measured in that stay, both unknown when the prediction is made. It therefore answers a conditional question— whether a patient who returns to the ICU returns in a worse state—and patients who die or are never readmitted do not contribute.
P3 *Prediction time and predictors*. For CSI windows, predict at ICU discharge of stay *t* and use laboratory values charted up to that time. This matters most when stays *t* and *t* + 1 belong to the same hospital admission, where whole-admission aggregation places the next stay’s laboratory values in the inputs and in both CSI values. For mortality windows, predict 24 h after ICU admission and restrict the current stay’s measurements to before that time. Replace the length of stay with elapsed time at the index. Remove the discharge-code and simulated counts and the constant feature. Limit prior-condition flags to admissions discharged before the index and correct their ICD-10 prefixes. Correct the item identifiers of Table 9.
P4 *Partitions*. Split by patient (stratified at the patient level), save patient identifiers, and add an automated test asserting zero overlap. Keep the test partition untouched until the final evaluation. Add a temporal holdout by care period where the data allow.
P5 *Preprocessing*. Use forward fill only, with missingness indicators and time since the last measurement. Fit imputation and scaling on training patients only. Compute temporal descriptors on real stays, with a history-length feature or padding mask.
P6 *Selection*. Choose hyperparameters, early stopping, calibration, thresholds, and ensemble composition on validation data or by cross-validation within training. Pre-specify the primary comparison: on the primary endpoint, the boosting model selected on validation against the sequence model selected on validation, under the same calibration and threshold policy. Cross-fit any stacker. Evaluate the test partition once.
P7 *Fair comparison and repetition*. Use comparable tuning budgets, padding masks, and concatenated final states for the BiGRU. Run at least five seeds or five repeated patient-level splits for every model, and report the mean and standard deviation.
P8 *Uncertainty*. Report patient-clustered bootstrap 95% intervals for every metric and a paired bootstrap of the AUROC, AUPRC, and F1 differences for the primary comparison only. All other comparisons are exploratory.
P9 *Calibration and operating points*. Report the Brier score, calibration intercept and slope, and reliability curves (Van Calster et al., 2019). Recalibrate the averaged ensemble output. Report fixed-sensitivity operating points, alert rates, and decision curves (Vickers & Elkin, 2006).
P10 *Ablations for the research question*. Fit a final-stay-only boosting model, a flattened-sequence-only model, a descriptors-only model, and logistic regression on the same features. Evaluate them also on windows with at least two real stays in their history, where temporal change can be observed.
P11 *Leakage ladder on this task*. Starting from the original pipeline, remove one violation at a time (sample-level split, whole-stay and whole-admission aggregation, length of stay, code-derived counts, backward fill, full-cohort imputation, test-set model choice). Report the change in each metric for both tracks. This applies the method of Akshay et al. (2026) to the present task; only these experiments can show how much the results of Section 6 were inflated.
P12 *Reproducibility*. Pin the software environment. Record the run identifier, commit, configuration, seeds, and data hashes. Generate every table and figure from the logged run, and test split disjointness, time windows, and the fitting scope of preprocessing automatically.

**Table 14:** Cohort flow (top) and census (bottom) of the corrected run.

| Step | ICU stays | Patients |
|---|---|---|
| All ICU stays | 94,458 | 65,366 |
| Eligible stays (cardiac code in this or an earlier admission; adult) | 63,742 | 42,440 |
| All ICU stays of patients with an eligible stay (history included) | 66,155 | 42,440 |
| Quantity | Value |  |
| Patients with an eligible ICU stay | 42,440 |  |
| ICU stays of these patients (history included) | 66,155 |  |
| Eligible ICU stays | 63,742 |  |
| Patients with 1 ICU stay | 29,957 |  |
| Patients with 2 ICU stays | 7,559 |  |
| Patients with 3 ICU stays | 2,563 |  |
| Patients with 4 ICU stays | 1,082 |  |
| Patients with 5 ICU stays | 522 |  |
| Patients with 6 ICU stays | 277 |  |
| Patients with 7+ ICU stays | 480 |  |
| Transitions (eligible stays with a next ICU stay) | 21,302 |  |
| CSI worsening at the next stay | 10,388 (48.8%) |  |
| Current-stay CSI = 0 | 927 |  |
| Next ICU stay in the same admission | 7,106 |  |
| Days to the next ICU stay, median (IQR) | 35.0 (4.5–271.3) |  |
| Next ICU stay within 365 days | 16,698 |  |
| Windows with 1 real stay | 10,876 |  |
| Windows with 2 real stays | 4,480 |  |
| Windows with 3 real stays | 2,192 |  |
| Windows with 4 real stays | 1,197 |  |
| Windows with 5 real stays | 711 |  |
| Windows with 6 real stays | 1,846 |  |
| Troponin T measured in both stays | 2,532 (1,096 worsening) |  |
| Troponin T measured in neither stay | 11,676 (5,935 worsening) |  |
| Troponin T measured in the current stay only | 3,761 (189 worsening) |  |
| Troponin T measured in the next stay only | 3,333 (3,168 worsening) |  |
| NT-proBNP measured in both stays | 115 (57 worsening) |  |
| NT-proBNP measured in neither stay | 18,882 (9,203 worsening) |  |
| NT-proBNP measured in the current stay only | 1,179 (150 worsening) |  |
| NT-proBNP measured in the next stay only | 1,126 (978 worsening) |  |
| Primary analysis: transitions with the same troponin T and NT-proBNP status in both stays | 12,882 |  |
| CSI worsening at the next stay | 6,386 (49.6%) |  |
| Secondary samples (eligible stays of at least 24 h, alive at 24 h) | 51,962 |  |
| In-hospital deaths after 24 h | 6,870 (13.2%) |  |
| Original windowing on these stays: windows | 44,351 |  |
| labelled by mortality | 42,440 (95.7%) |  |

## 8 Results Under the Corrected Protocol

This section reports the single test evaluation of the protocol of Section 7 on MIMIC-IV 3.1 (DOI 10.13026/kpb9-mt58), run `20261109-215706-56a27ae` at commit `56a27ae` . An operating-system restart interrupted the run once, before any test metric had been computed; it was resumed under the same identifier with unchanged code and data. Every number is generated from that run’s records, and counts below ten are suppressed.

### 8.1 Cohort

Table 14 gives the cohort flow and census. 42,440 patients had an eligible ICU stay. Of the 21,302 transitions between consecutive ICU stays, 10,388 (48.8%) were labelled worsening. Where a cardiac marker was measured in only one of the two stays, the label depended strongly on which stay that was. The primary analysis therefore uses the 12,882 transitions with the same troponin T and NT-proBNP status in both stays, of which 6,386 (49.6%) were labelled worsening. The secondary endpoint has 51,962 samples with 6,870 in-hospital deaths (13.2%). Applied to the same stays, the original windowing would label 95.7% of its windows by mortality. Table 15 gives the patient-level partitions.

**Table 15:** Patient-level partitions of the corrected run: samples and events by endpoint.

| Split | Partition | Patients | Primary | Worsening | All transitions | Worsening | Secondary | Deaths |
|---|---|---|---|---|---|---|---|---|
| Random | Training | 25,926 | 9,010 | 4,419 | 14,906 | 7,241 | 36,379 | 4,808 |
|  | Validation | 5,556 | 1,966 | 998 | 3,199 | 1,564 | 7,838 | 1,030 |
|  | Test | 5,556 | 1,906 | 969 | 3,197 | 1,583 | 7,745 | 1,032 |
| Temporal | Training | 24,910 | 9,456 | 4,677 | 15,655 | 7,667 | 35,920 | 4,579 |
|  | Validation | 5,338 | 1,966 | 1,004 | 3,253 | 1,603 | 7,665 | 993 |
|  | Test | 6,790 | 1,460 | 705 | 2,394 | 1,118 | 8,377 | 1,298 |

Primary: the primary analysis population (same marker status in both stays). Patients: patients with at least one sample.

### 8.2 Primary Comparison

Table 3 reports every model on the test partition of the random split: the first seed with patient-clustered bootstrap 95% intervals, and the mean and standard deviation over 5 seeds. The models selected on validation AUPRC were Soft vote for gradient boosting and BiLSTM-attention for the sequence models. Their test AUROC was 0.719 (0.695–0.740) and 0.676 (0.651–0.699), and their AUPRC 0.695 (0.665–0.726) and 0.647 (0.619–0.680), respectively. In the pre-specified paired comparison (Table 4), the differences, gradient boosting minus sequence model, were 0.042 (0.027–0.058) in AUROC (two-sided bootstrap *p*-value *<*0.002) and 0.048 (0.030–0.068) in AUPRC (*p*-value *<*0.002); both 95% intervals lie above zero, in favour of gradient boosting. Hence temporal feature gradient boosting outperformed the sequence models in both AUROC and AUPRC. Fig. 1 shows the ROC and precision–recall curves of the two models.

**Figure 1:**
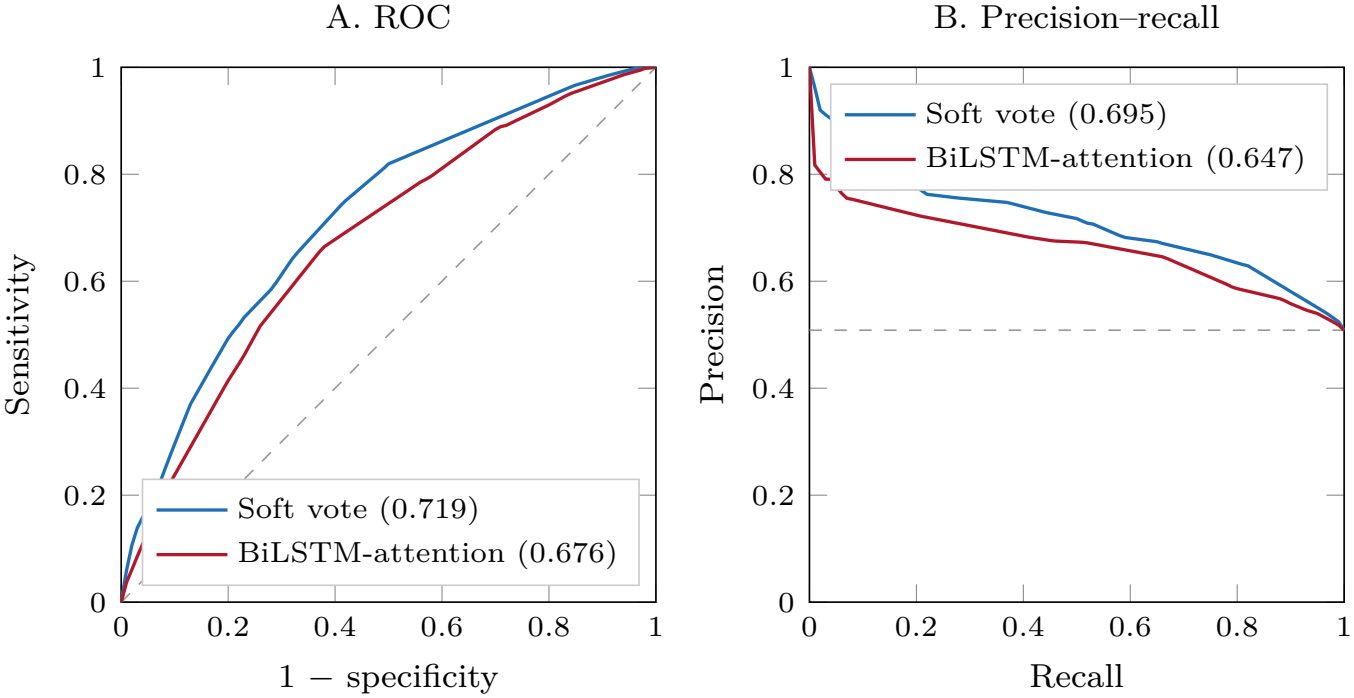
Test-set ROC (A) and precision–recall (B) curves of the gradient-boosting and sequence models selected on validation, primary analysis.

**Figure 2:**
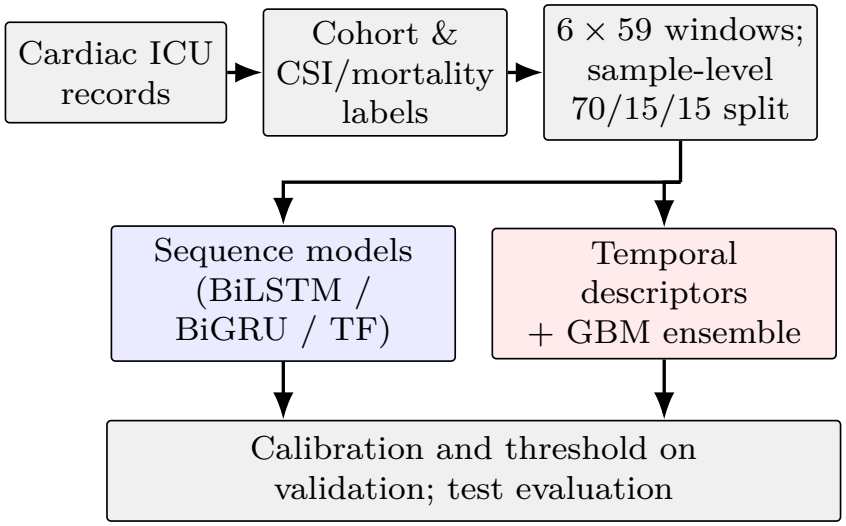
Dual-track pipeline as implemented in the original protocol: sequence models consume six-stay windows, while the boosting track consumes engineered temporal descriptors of the same windows.

**Figure 3:**
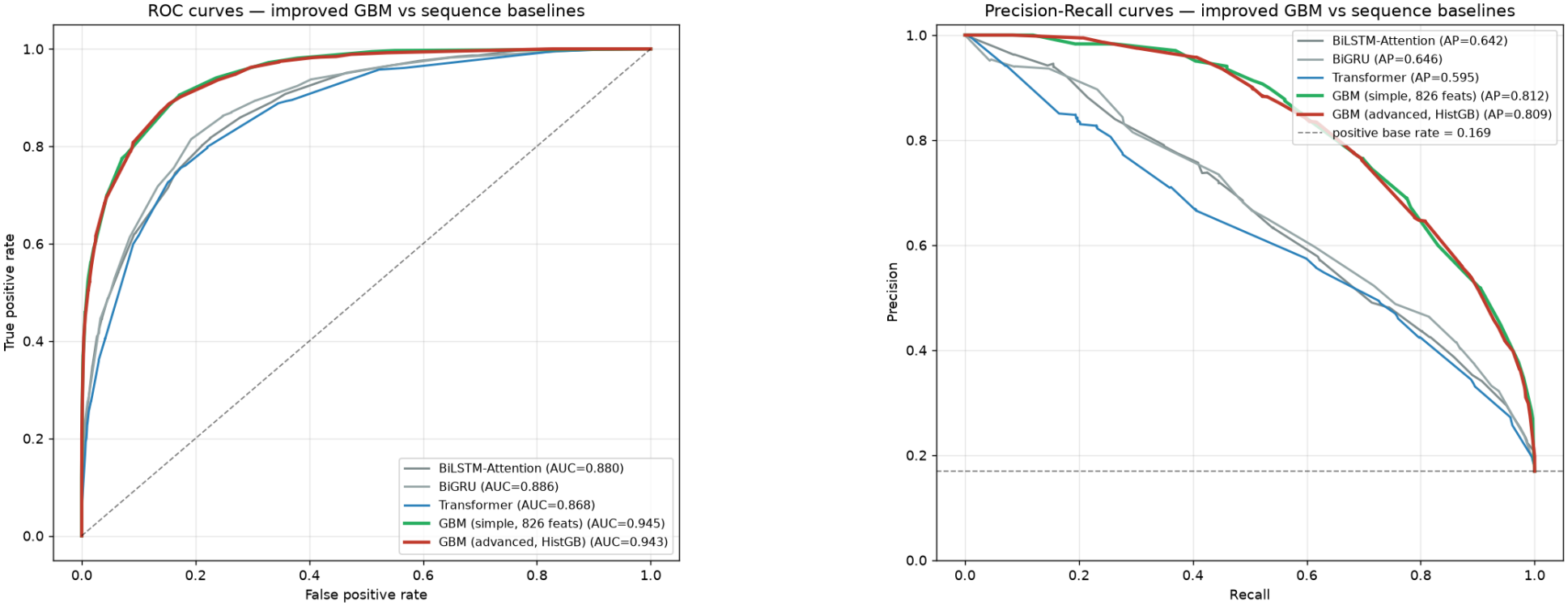
Test-set ROC and precision–recall curves from calibrated probabilities of the R2 sequence models, the simple 826-feature model, and the tuned HistGradientBoosting backend. Legend values match Tables 10 and 11. The ensembles are not shown because their per-window probabilities were not retained.

**Figure 4:**
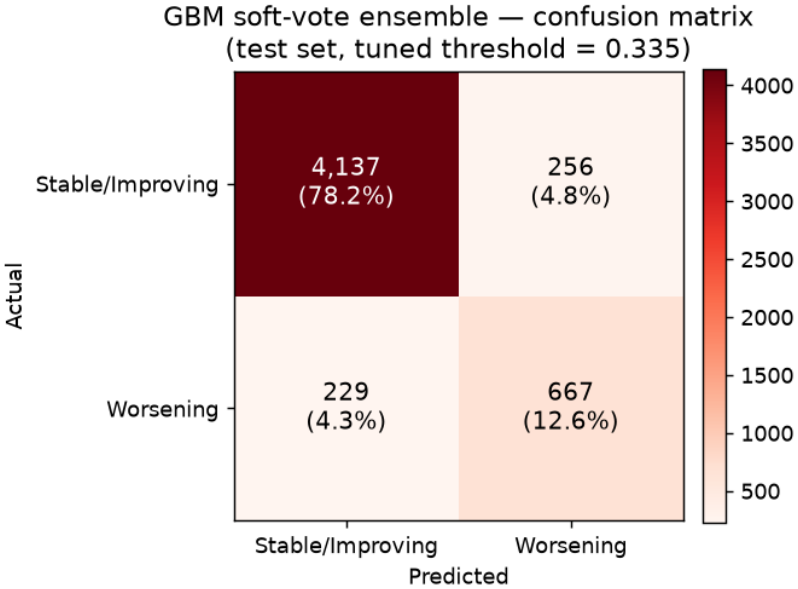
Test-set confusion matrix of the soft-voting ensemble at its validation-selected threshold.

### 8.3 Calibration and Operating Points

The Brier score was 0.214 (0.206–0.222) for Soft vote and 0.227 (0.220–0.234) for BiLSTM-attention, and the calibration slope 0.839 (0.699–0.994) and 0.727 (0.518–0.938). Fig. 5 shows reliability and decision curves, and Table 16 the operating points whose thresholds were chosen on validation data. For Soft vote, the highest validation threshold reaching the target sensitivity was the maximum-F1 threshold itself, so its two rows coincide.

**Table 16:**
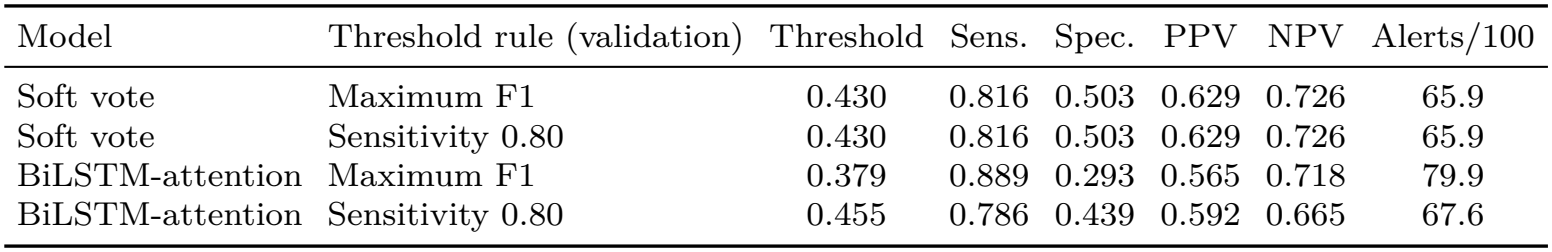
Operating points on the test partition, with thresholds chosen on validation data.

**Figure 5:**
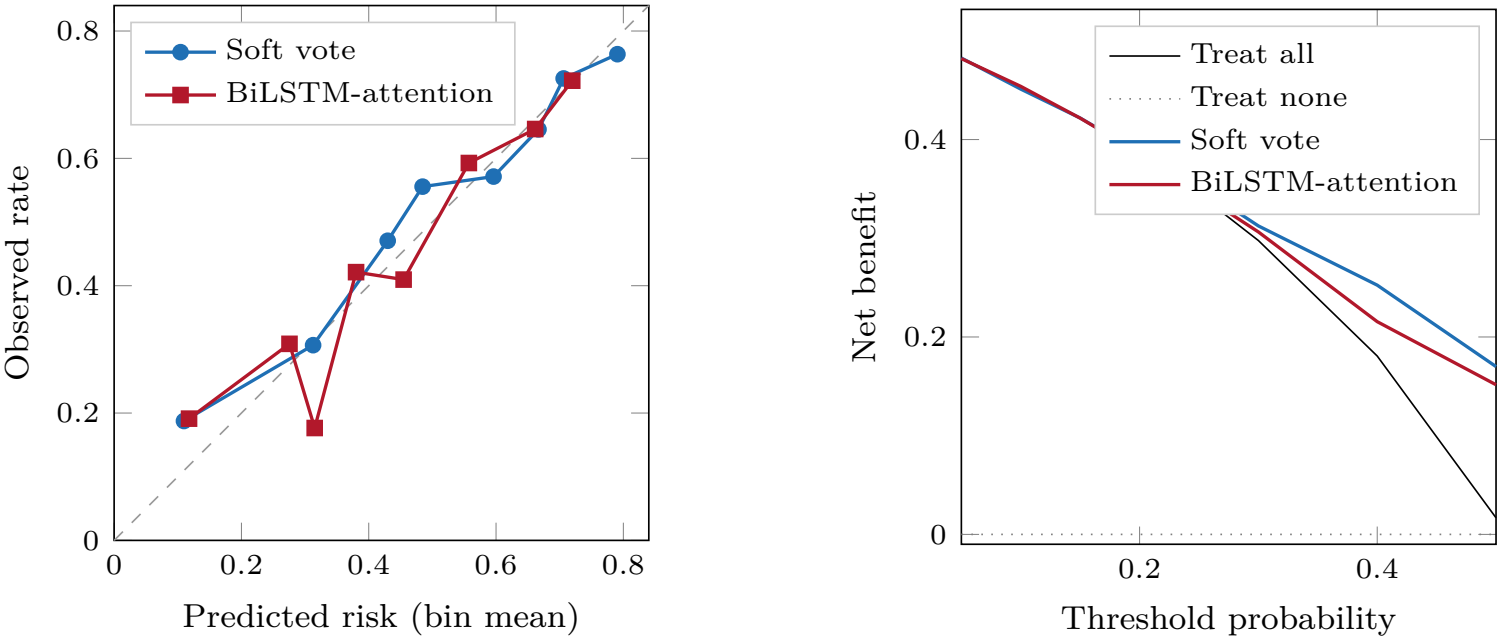
Reliability curves (left) and decision curves (right) of the two compared models on the test partition, primary analysis.

### 8.4 Ablations, Sensitivity Analyses, and Subgroups

Table 5 reports the ablations of P10, the two compared models on windows with at least two real stays, and the sensitivity analyses. On all transitions, whatever the measurement status of the markers, the comparison of the models selected on validation (HistGB and Transformer) gave differences of 0.026 (0.015– 0.036) in AUROC and 0.029 (0.014–0.044) in AUPRC; both 95% intervals lie above zero, in favour of gradient boosting. On the temporal split, Soft vote reached AUROC 0.743 (0.721–0.766) and BiLSTM-attention 0.691 (0.664–0.719). Table 17 gives exploratory subgroup results, and Table 18 the secondary endpoint, in-hospital mortality, which is analyzed separately.

**Table 17:** Exploratory subgroup results (test partition, primary analysis). History counts the ICU stays in the input window, up to six; “6 stays” includes patients with six or more.

| Group | Level | Samples | Worsening | Soft vote AUROC | BiLSTM-attention AUROC |
|---|---|---|---|---|---|
| sex | Female | 846 | 420 | 0.721 (0.689–0.752) | 0.679 (0.644–0.711) |
| sex | Male | 1,060 | 549 | 0.715 (0.684–0.745) | 0.671 (0.643–0.700) |
| age band | 65-79 | 739 | 390 | 0.728 (0.695–0.760) | 0.675 (0.638–0.709) |
| age band | <65 | 789 | 366 | 0.696 (0.662–0.729) | 0.671 (0.637–0.704) |
| age band | ≥80 | 378 | 213 | 0.733 (0.686–0.781) | 0.685 (0.634–0.735) |
| admission | Emergency/urgent | 1,447 | 728 | 0.727 (0.700–0.753) | 0.679 (0.651–0.708) |
| admission | Other | 459 | 241 | 0.694 (0.642–0.743) | 0.664 (0.617–0.711) |
| cardiac unit | Cardiac ICU | 539 | 279 | 0.731 (0.685–0.772) | 0.679 (0.634–0.721) |
| cardiac unit | Other ICU | 1,367 | 690 | 0.715 (0.690–0.742) | 0.677 (0.649–0.705) |
| history | 1 stay | 926 | 500 | 0.730 (0.699–0.759) | 0.680 (0.647–0.713) |
| history | 2 stays | 415 | 201 | 0.694 (0.645–0.740) | 0.702 (0.649–0.751) |
| history | 3-5 stays | 397 | 193 | 0.722 (0.670–0.766) | 0.654 (0.602–0.703) |
| history | 6 stays | 168 | 75 | 0.688 (0.620–0.756) | 0.639 (0.571–0.701) |

**Table 18:** Secondary endpoint: in-hospital mortality 24 h after ICU admission, random patient-level split (first seed).

| Model | AUROC (95% CI) | AUPRC (95% CI) | Brier | Cal. slope | ECE | F1 |
|---|---|---|---|---|---|---|
| HistGB | 0.816 (0.803–0.828) | 0.411 (0.381–0.445) | 0.095 | 0.89 | 0.009 | 0.445 |
| LightGBM | 0.818 (0.805–0.832) | 0.410 (0.381–0.442) | 0.094 | 0.91 | 0.009 | 0.436 |
| XGBoost | 0.817 (0.804–0.830) | 0.403 (0.373–0.435) | 0.095 | 0.86 | 0.011 | 0.453 |
| Soft vote | 0.821 (0.809–0.834) | 0.413 (0.384–0.446) | 0.094 | 0.88 | 0.011 | 0.453 |
| Stacked | 0.822 (0.809–0.835) | 0.416 (0.386–0.448) | 0.094 | 0.90 | 0.012 | 0.457 |
| BiLSTM-attention | 0.808 (0.794–0.822) | 0.389 (0.360–0.424) | 0.096 | 0.85 | 0.011 | 0.445 |
| BiGRU | 0.804 (0.790–0.819) | 0.392 (0.363–0.425) | 0.097 | 0.87 | 0.013 | 0.433 |
| Transformer | 0.810 (0.796–0.824) | 0.405 (0.376–0.441) | 0.096 | 0.86 | 0.012 | 0.440 |
| Logistic regression | 0.766 (0.749–0.782) | 0.348 (0.319–0.379) | 0.100 | 0.87 | 0.011 | 0.398 |

## 9 Discussion

Under the corrected protocol, temporal feature gradient boosting outperformed the sequence models in both AUROC and AUPRC on the primary analysis (Table 4). The comparison is between the model of each family selected on validation, evaluated once on patients unseen in training, on transitions whose label cannot change merely because a cardiac marker was measured in only one of the two stays. On all transitions, a population in which test ordering affects the label, temporal feature gradient boosting outperformed the sequence models in both AUROC and AUPRC. Gradient boosting also had the higher AUROC on the temporal split and the higher point estimates on windows with at least two real stays, where change between stays can be observed (Table 5).

The ablations qualify what this result means for the research question. Gradient boosting given only the final stay, and gradient boosting given only the temporal descriptors, reached AUROC and AUPRC within the 95% intervals of the full model (Table 5). The advantage over the sequence models therefore did not come from the engineered descriptors of change: a tree ensemble on the current stay alone performed about as well. Histories were short, and nearly half of the test transitions started from a patient’s first ICU stay (Table 17), which leaves little trajectory for either family to exploit. What the corrected run supports is that gradient boosting on engineered tabular features discriminated better than the sequence models, not that modelling the trajectory is what helped. Discrimination was moderate for both families. The calibration slopes of both selected models were below one, with intervals that exclude one, so their predicted risks were too extreme; and at the thresholds chosen on validation, both flagged most transitions at low specificity (Table 16). Neither operating point would be suitable for decision support without a threshold set against explicit costs. The corrected and original results are not comparable as estimates: they differ in label, population, database version, predictors, and evaluation.

The remainder of this section concerns the original protocol.

Under the original protocol, gradient boosting on engineered temporal descriptors had consistently higher discrimination than the sequence models. This held in every stored evaluation, by margins larger than the approximate sampling uncertainty. This is the observation that motivated the research question. That protocol cannot answer it, for four reasons that the audit makes concrete.

First, the label is not primarily a measure of cardiac progression. Because the CSI rule applies only to patients with at least seven ICU stays, the comparison is probably dominated by discrimination of in-hospital mortality. Second, for mortality-labelled windows the inputs summarize the final stay up to death, together with its length and the admission’s discharge diagnosis count. In Akshay et al. (2026), look-ahead and an outcome-derived predictor inflated discrimination on a different dataset. The outcome-derived predictor inflated the flexible tree ensemble but not logistic regression. That study also noted that aggregation over whole stays ending in death would likely inflate performance more than it could measure. The final stay’s length of stay was among the seven most important features here (Table 13). Part of the boosting track’s advantage may therefore reflect better use of outcome-proximal information rather than better use of temporal structure. Only the experiments in P10 and P11 can show how large that part is. Third, the data offer little temporal signal for the descriptors to exploit: single-stay windows contain six identical positions, and the most important features were final-stay snapshots rather than descriptors of change. The original report’s statement that “the temporal representation drove most of the gain” is therefore unsupported and has been withdrawn. Fourth, windows were split without regard to patient, and the reported ensemble was chosen on the test set among variants that are statistically indistinguishable.

The sequence models were also not given an equal opportunity. They had fixed hyperparameters, no padding masks, a BiGRU representation that discards most of the backward pass, and best checkpoints at epoch 2 under R2. The same Transformer architecture ranged from 0.868 to 0.917 in AUROC across stored evaluations. A corrected comparison needs equal tuning budgets and repeated seeds (P7) before any statement about model families can be made.

An AUROC of 0.9462 for a label that is probably dominated by in-hospital mortality is itself a warning sign. The companion study recommends treating ICU mortality AUROCs near or above 0.95, or large advantages of flexible models, as a prompt to search for leakage (Akshay et al., 2026). The audit found the corresponding mechanisms here.

Calibration and threshold selection are first-class design choices (Niculescu-Mizil & Caruana, 2005; Van Calster et al., 2019). Both tracks fitted calibration and thresholds on validation data only, which is sound. However, calibration was never measured, the averaged ensemble output was not recalibrated, and the F1-maximizing threshold ignores the different costs of missed and false alerts. At the reported operating point the ensemble flags 17.5 windows per 100, and its precision is prevalence-dependent (Table 12). Any decision-support setting would need thresholds chosen against an explicit utility or workload constraint.

No deployment claim is made. The repository’s deployable bundle contains a single backend selected by test-set F1, not the ensemble evaluated here, and a compact artifact would not imply bedside readiness.

## 10 Limitations and Threats to Validity

The first five paragraphs concern the original protocol, the sixth the corrected one.

### Construct validity

CSI is hand-engineered, not externally validated against clinician-adjudicated progression, sensitive to testing intensity, and partly built from an incorrectly identified variable. The label merges CSI transitions with in-hospital mortality, and its composition is unknown.

### Internal validity

The protocol has the violations listed in Table 1: no prediction time, whole-stay and whole-admission aggregation, outcome-proximal predictors, backward fill, imputation before splitting, sample-level splitting with overlapping windows, and test-set choice of the reported model. Their combined effect on each track is unknown.

### Statistical conclusion validity

There is one partition and no repeated seeds. The intervals in Table 2 are approximate, ignore window overlap and selection, and cannot support paired tests. Many configurations were evaluated against one test set.

### External validity

The data come from a single center and were split at random without temporal or external validation. Eligibility depends on diagnoses recorded in any admission, including later ones. Results may not transfer to other hospitals, periods, or a prospectively defined cardiac population. No subgroup analysis (age, sex, race, admission type, cardiac subtype, history length) was performed, and sex was not retained in the arrays.

### Reproducibility

The arrays behind every result cannot be regenerated from the current code. The R1 re-run has no script or seed, and software versions were not recorded.

### Corrected protocol

CSI remains hand-engineered and unvalidated against clinician-adjudicated progression, and the primary population was restricted after the cohort census, though before any model was trained. The primary endpoint answers a conditional question, as stated in P2, and contains only patients with at least two ICU stays, many with short histories. All data come from one center; the temporal holdout (2020–2022) covers the COVID-19 pandemic and offers less follow-up for a return stay. The leakage ladder (P11) was not run, so how much the documented violations inflated the original results remains unmeasured.

Accordingly, the original results support only internal, retrospective statements about the original protocol. The corrected results are internal estimates for one center, with a single pre-specified comparison and exploratory secondary analyses. Neither set of results establishes clinical utility or generalization beyond the data studied.

## 11 Reproducibility and Artifact Availability

The code and the stored aggregate results are available from the authors on request (see Declarations). The cohort construction, window building, model training, and figure scripts are in the folders `src/preprocessing, src/model_training`, and `src/reporting` of the code. The stored aggregate results of the original experiments are in legacy/results. Every number in Section 6 and Appendix C is generated from those files by the script `make_tables.py` in `Paper/cardiac_progression_revised/scripts` . The script also checks that each stored confusion matrix reproduces its stored metrics.

The following are not available for the original experiments: the model-ready arrays, per-window predictions of the ensembles, trained models, training logs, the script of the R1 re-run, and the software versions of the runs. Raw and derived MIMIC-IV data cannot be redistributed; credentialed users must obtain MIMIC-IV from PhysioNet.

The corrected protocol is implemented in `src/cardiac_progression`, with its analysis plan in `configs/progression_config.json` (tag `progression-plan-v1` ) and pinned package versions in `requirements-progression.txt` . Automated tests on synthetic data check item identifiers, the CSI definition, prediction-time bounds, forward-only imputation, patient-disjoint partitions, and that a run which is not reportable cannot write into the paper. Every number, table, and figure of Section 8 is generated by `make_assets.py` from the records of run `20261109-215706-56a27ae` (commit `56a27ae`, configuration hash 08c34fd0da63), which also store the input-data hashes, the software environment, and a log of every test-set evaluation.

## 12 Conclusion

This paper formulated longitudinal cardiac progression prediction on MIMIC-IV 2.1 six-stay ICU windows and compared end-to-end sequence models with calibrated gradient boosting over engineered temporal descriptors. Under the original protocol, a soft-voting HistGradientBoosting–LightGBM–XGBoost ensemble reached F1 0.7334 and ROC-AUC 0.9462 on the held-out windows. Sequence models reached ROC-AUC 0.868–0.886 under the same calibration and threshold policy, and 0.9168 in a separately reported Transformer run.

A code-level audit shows that this protocol does not meet the standard the research question requires. The label is a composite in which CSI transitions occur only for patients with at least seven ICU stays. Features extend to the end of stays and admissions. Partitions are not patient-disjoint, and the reported model was chosen on the test set. The corrected protocol, fixed before any model was trained, makes the CSI transition between consecutive ICU stays the primary endpoint, analyzes in-hospital mortality separately, and evaluates each model once on patients unseen in training. On MIMIC-IV 3.1, temporal feature gradient boosting outperformed the sequence models in both AUROC and AUPRC (AUROC difference 0.042 (0.027– 0.058), AUPRC difference 0.048 (0.030–0.068)). This answers the research question for patients who return to the ICU with the same cardiac markers measured in both stays, at a single center. The ablations show that the advantage did not depend on the temporal descriptors, since gradient boosting on the final stay alone performed about as well. External validation and a clinically validated measure of progression are needed before any translational claim is made.

## Supporting information

TRIPOD+AI reporting checklist

## Ethics and Broader Impact

The main risk of this work is that its models or numbers are taken as evidence for clinical decision support. The original-protocol results are likely optimistic (Section 5) and should not be quoted without the audit. Under the corrected protocol, both compared models had moderate discrimination, calibration slopes below one, and low specificity at the thresholds chosen on validation (Section 8); deployed without prospective validation, such a model could produce many false alerts or invite misplaced reliance. The exploratory subgroup analysis covered sex, age band, admission type, ICU type, and history length, but not race or ethnicity, so differences in performance between such groups are unknown. We report the models as research results only and state the conditions under which the comparison holds.

MIMIC-IV is a deidentified critical-care database released through PhysioNet (Johnson et al., 2023; 2022; Goldberger et al., 2000); its use requires credentialing and acceptance of the data-use agreement, and derived row-level data and models must be treated as sensitive. The corrected run used MIMIC-IV 3.1, downloaded by the first author under credentialed access after signing the data-use agreement. Raw and row-level derived data were processed only on that author’s computer, outside the code repository. In line with PhysioNet’s guidance on online services, they were not shared with online tools, including the AI system named in the footnote on the first page, which received only aggregate reports with counts below ten suppressed. How the copy of MIMIC-IV 2.1 used in the original experiments was obtained is not recorded (Section 4). This paper reports a retrospective methodological study only. It is a secondary analysis of the deidentified MIMIC-IV database: the Institutional Review Board at the Beth Israel Deaconess Medical Center granted a waiver of informed consent and approved the sharing of the MIMIC-IV research resource (Johnson et al., 2023), and the data were accessed under the PhysioNet Credentialed Health Data Use Agreement. No separate ethics approval was obtained from the authors’ institution. The models are not approved for, validated for, or intended for clinical use. Any interactive demonstration of the research prototype uses synthetic scenarios and must not be confused with the results above.

## Declarations

### Data availability

MIMIC-IV is available to credentialed users from PhysioNet (version 3.1, https://doi.org/10.13026/kpb9-mt58) under its data-use agreement; the authors cannot redistribute raw or row-level derived data. The aggregate results behind every table and figure are available from the authors on request.

### Code availability

The code for the original and the corrected pipelines, the analysis plan, and the scripts that generate every table and figure are available from the authors on request.

### Protocol and registration

The analysis plan of the corrected run was fixed in a version-controlled file before any model was trained (Section 7); it is available from the authors on request. The study was not registered.

### Patient and public involvement

Patients and the public were not involved in the design, conduct, reporting, or dissemination of this research.

### Reporting guideline

A completed TRIPOD+AI checklist (Collins et al., 2024) is provided as a supplementary file.

### Use of AI tools

Described in the footnote on the first page.

## Acknowledgments

The authors thank the PhysioNet and MIMIC teams for providing deidentified critical-care data that enable reproducible clinical machine-learning research.

## A Literature Comparison

## B Original Protocol: Implementation Details

This appendix gives details of the original protocol summarized in Section 4.

### Variables

Extracted variables are heart rate; systolic, diastolic, and mean blood pressure; respiratory rate; temperature; oxygen saturation; “fingerstick” glucose; troponin T; “troponin I”; “BNP”; NT-proBNP; creatinine; BUN; laboratory glucose; potassium; sodium; chloride; bicarbonate; hematocrit; hemoglobin; WBC; and platelets. Table 9 shows that three of these variables are not what their names state. Contextual variables are:

- *Demographics and admission:* age and admission type (emergency/urgent, elective).
- *Stay timing:* ICU length of stay of the stay itself, days since the previous ICU stay, days since the first ICU stay, and visit index.
- *Prior conditions:* prior myocardial infarction, heart failure, and arrhythmia. These are patient-level flags computed over all admissions, including later ones. The ICD-10 myocardial-infarction flag uses the dotted prefix I25.2, which cannot match MIMIC-IV’s undotted codes, so that flag reflects ICD-9 code 412 only.
- *Code-derived counts:* `num_procedures` is the number of ICD diagnosis codes of the admission, which are assigned at discharge. `num_medications` is simulated as round(1.5 ×`num_procedures`), not extracted from prescriptions.
- *Constant:* `icu_flag`, which equals 1 for every stay.

### Sequence models and training recipes

Three neural classifiers consume the raw (6 × 59) sequence:

- **BiLSTM-attention:** two-layer bidirectional LSTM (hidden size 128, dropout 0.3) with attention pooling over visit representations and a fully connected classification head.
- **BiGRU:** two-layer bidirectional GRU with the same hidden size and dropout. It classifies from the output at the last time step, where the backward direction has seen only that step.
- **Transformer encoder:** each visit is projected to *d*_model_ = 128; a learnable classification token is prepended; sinusoidal positional encoding is added; three encoder layers with eight heads, feed-forward width 512, and dropout 0.1 produce a sequence representation for a two-layer classification head (Vaswani et al., 2017).

No padding mask is used, so padded copies of the first stay are processed as real stays. All models use weighted binary cross-entropy, AdamW, and gradient clipping, implemented in PyTorch (Paszke et al., 2019). Two training recipes produced the stored results:

- **R1** (original recipe): as recorded with the stored results, learning rate 3 ×10^*−*4^, batch size 128, up to 80 epochs, and early stopping on validation loss with patience 12. The positive-class weight equals the class ratio. Evaluation uses raw probabilities at threshold 0.5. No random seed was fixed. R1 was run once in Google Colab (NVIDIA Tesla T4). It was later re-run on the arrays used by the boosting track, but no script, seed, or log was retained for the re-run.
- **R2** (improved recipe, single run): learning rate 10^*−*3^ for the recurrent models and 3 ×10^*−*4^ for the Transformer, checkpoint selection on validation PR-AUC, a milder positive-class weight (square root of the class ratio), and a cosine learning-rate schedule. The script seeds PyTorch and NumPy (default 42), but the stored results do not record the seed used. Probabilities are isotonically calibrated on validation, and the F1-maximizing threshold is chosen on validation. This is the same calibration and threshold policy as the boosting track.

A gated temporal attention network (GTAN, one seed, focal loss) was also trained under the R2 policy and is reported in Appendix C.

### Selected gradient-boosting hyperparameters

The selected hyperparameters were: HistGradientBoosting with learning rate 0.08, 63 leaf nodes, and 20 samples per leaf; LightGBM with learning rate 0.05, 63 leaves, and 20 child samples; and XGBoost with learning rate 0.03, depth 6, and subsample 0.8.

### Experimental setup

R1 neural training was performed in Google Colab on an NVIDIA Tesla T4 GPU; boosting models were trained on CPU. The software stack uses Python with scikit-learn, PyTorch, LightGBM, and XGBoost (Pedregosa et al., 2011; Paszke et al., 2019). Library versions and hardware for the individual runs were not recorded. A research-prototype demonstration accompanying the codebase uses synthetic patient scenarios; no number in this paper comes from the demonstration.

## C Original Protocol: Additional Tables and Figures

This appendix holds the tables and figures of the original experiments referred to in Sections 4–6. Table 8 lists every test-set evaluation stored by the R2 sequence-model, GTAN, and gradient-boosting scripts, with both raw probabilities at threshold 0.5 and calibrated probabilities at the validation-selected threshold. GTAN reached AUROC 0.820 and F1 0.504 with one seed. The R1 runs stored only the metrics in Table 10.

## D Corrected Protocol: Additional Results

This appendix holds the cohort, partition, calibration, operating-point, subgroup, and secondary-endpoint results of the corrected run referred to in Section 8.

## Footnotes

1 The authors used an AI system (Claude, Anthropic) to audit the analysis code, to write and test the corrected pipeline, to generate the tables of this revision from the stored result files, and to draft the revised text. It never received row-level patient data. The authors reviewed the code, results, and text and take full responsibility for the content.

