## Supplementary material for "Longitudinal Cardiac Progression Prediction From ICU Records: Comparing Sequence Models and Temporal Feature Gradient Boosting": TRIPOD+AI reporting checklist

### TRIPOD+AI checklist

Checklist items from Collins GS, Moons KGM, Dhiman P, et al. TRIPOD+AI statement. BMJ 2024;385:e078378 (checklist version 11 January 2024). D = development, E = evaluation. “Where reported” refers to the sections, tables and figures of the manuscript. The study develops models and evaluates them internally (patient-level random split and temporal holdout) on MIMIC-IV 3.1; the original experiments on MIMIC-IV 2.1 are reported and audited (Sections 4–6).

| Section / topic | Item | D/E | Checklist item | Status | Where reported / comment |
|---|---|---|---|---|---|
| **Title** | | | | | |
| Title | 1 | D;E | Identify the study as developing or evaluating the performance of a multivariable prediction model, the target population, and the outcome to be predicted | Reported | Title (ICU records, cardiac progression, comparison of model families); the abstract states that models are developed and evaluated. |
| **Abstract** | | | | | |
| Abstract | 2 | D;E | See TRIPOD+AI for Abstracts checklist | Partly | Abstract. It was not checked item by item against the TRIPOD+AI for Abstracts checklist. |
| **Introduction** | | | | | |
| Background | 3a | D;E | Explain the healthcare context (including whether diagnostic or prognostic) and rationale for developing or evaluating the prediction model, including references to existing models | Reported | Sections 1–2 (prognostic; related models in Section 2 and Table 6). |
| | 3b | D;E | Describe the target population and the intended purpose of the prediction model in the context of the care pathway, including its intended users | Partly | Target population: Sections 3 and 7 (P2: patients who return to the ICU). The models are research results, not intended for clinical use (Ethics and Broader Impact); intended users are not specified. |
| | 3c | D;E | Describe any known health inequalities between sociodemographic groups | Not reported | |
| Objectives | 4 | D;E | Specify the study objectives, including whether the study describes the development or validation of a prediction model (or both) | Reported | Section 1 (research question and contributions). |
| **Methods** | | | | | |
| Data | 5a | D;E | Describe the sources of data separately for the development and evaluation datasets, the rationale for using these data, and representativeness of the data | Reported | Sections 4.1 and 7 (P1): routine-care EHR data from MIMIC-IV 2.1 and 3.1; development and evaluation data come from the same source. Representativeness: Section 10. |
| | 5b | D;E | Specify the dates of the collected participant data, including start and end of participant accrual; and, if applicable, end of follow-up | Partly | The temporal holdout (2020–2022) is stated in Section 10; the full date range of the data is not stated. |
| Participants | 6a | D;E | Specify key elements of the study setting including the number and location of centres | Reported | Intensive care units of a single centre (Section 10; Beth Israel Deaconess Medical Center, Ethics and Broader Impact). |
| | 6b | D;E | Describe the eligibility criteria for study participants | Reported | Section 4.1 (original); Section 7 (P2) and Table 14 (corrected). |
| | 6c | D;E | Give details of any treatments received, and how they were handled during model development or evaluation, if relevant | Not reported | Treatments were not used as predictors or adjusted for. |
| Data preparation | 7 | D;E | Describe any data pre-processing and quality checking, including whether this was similar across relevant sociodemographic groups | Partly | Sections 4.2 and 7 (P3, P5); item identifiers checked (Table 9). Differences across sociodemographic groups were not examined. |
| Outcome | 8a | D;E | Clearly define the outcome that is being predicted and the time horizon, including how and when assessed, the rationale for choosing this outcome, and whether the method of outcome assessment is consistent across sociodemographic groups | Partly | Sections 3, 4.3 and 7 (P2, P3): CSI change at the next ICU stay (primary) and in-hospital mortality (secondary), with prediction times. Consistency across sociodemographic groups was not examined. |
| | 8b | D | If outcome assessment requires subjective interpretation, describe the qualifications and demographic characteristics of the outcome assessors | Not applicable | The outcome is computed from recorded measurements (Section 4.3). |

| Section / topic | Item | D/E | Checklist item | Status | Where reported / comment |
|---|---|---|---|---|---|
| | 8c | D;E | Report any actions to blind assessment of the outcome to be predicted | Not applicable | Outcome derived automatically from the records. |
| Predictors | 9a | D | Describe the choice of initial predictors and any pre-selection of predictors before model building | Reported | Section 4.2 and Appendix B (original); Section 7 (P3) (corrected). |
| | 9b | D;E | Clearly define all predictors, including how and when they were measured | Partly | Section 4.2 and Appendix B (original); Section 7 (P3, P5) gives the prediction time and changes for the corrected run, but not a full list of its predictors. |
| | 9c | D;E | If predictor measurement requires subjective interpretation, describe the qualifications and demographic characteristics of the predictor assessors | Not applicable | Predictors are recorded measurements and codes. |
| Sample size | 10 | D;E | Explain how the study size was arrived at, and justify that the study size was sufficient to answer the research question. Include details of any sample size calculation | Partly | All eligible patients were used (Tables 14 and 15). No sample size calculation was done. |
| Missing data | 11 | D;E | Describe how missing data were handled. Provide reasons for omitting any data | Reported | Section 4.2 (original); Section 7 (P2, P5): forward fill, missingness indicators, imputation fitted on training patients, and the restriction by marker measurement status. |
| Analytical methods | 12a | D | Describe how the data were used in the analysis, including whether the data were partitioned, considering any sample size requirements | Reported | Section 4.4 (original); Section 7 (P4) and Table 15 (patient-level random split and temporal holdout). |
| | 12b | D | Depending on the type of model, describe how predictors were handled in the analyses (functional form, rescaling, transformation, or any standardisation) | Reported | Sections 4.2, 4.6 and 7 (P5). |
| | 12c | D | Specify the type of model, rationale, all model-building steps, including any hyperparameter tuning, and method for internal validation | Reported | Sections 4.5, 4.6, Appendix B and Section 7 (P6, P7). |
| | 12d | D;E | Describe if and how any heterogeneity in estimates of model parameter values and model performance was handled and quantified across clusters | Not applicable | Single centre. Performance on a temporal holdout is reported (Section 8.4). |
| | 12e | D;E | Specify all measures and plots used (and their rationale) to evaluate model performance and, if relevant, to compare multiple models | Reported | Sections 4.7 and 7 (P8, P9). |
| | 12f | E | Describe any model updating (e.g., recalibration) arising from the model evaluation | Reported | Isotonic calibration on validation data (Section 4.6; Section 7, P6 and P9). |
| | 12g | E | For model evaluation, describe how the model predictions were calculated | Partly | Predictions are computed by the analysis code, available from the authors on request (Declarations). |
| Class imbalance | 13 | D;E | If class imbalance methods were used, state why and how this was done, and any subsequent methods to recalibrate the model or the model predictions | Partly | Original: weighted loss (Section 4.5, Appendix B) and calibration on validation. Corrected: the primary endpoint is nearly balanced (49.6% worsening); the class weighting used by the code is not described in the manuscript. |
| Fairness | 14 | D;E | Describe any approaches that were used to address model fairness and their rationale | Not reported | No fairness methods were used; exploratory subgroup results only (Table 17). |
| Model output | 15 | D;E | Specify the output of the prediction model. Provide details and rationale for any classification and how the thresholds were identified | Reported | Probabilities; thresholds chosen on validation data (Section 4.6; Section 7, P9; Table 16). |
| Training versus evaluation | 16 | D;E | Identify any differences between the development and evaluation data in healthcare setting, eligibility criteria, outcome, and predictors | Reported | Same source and definitions (Section 7, P4); differences of the temporal holdout discussed in Section 10. |

| Section / topic | Item | D/E | Checklist item | Status | Where reported / comment |
| --- | --- | --- | --- | --- | --- |
| Ethical approval | 17 | D;E | Name the institutional research board or ethics committee that approved the study and describe the participant-informed consent or the ethics committee waiver of informed consent | Reported | Ethics and Broader Impact. |
| **Open science** | | | | | |
| Funding | 18a | D;E | Give the source of funding and the role of the funders for the present study | Reported | Declarations (no specific funding). |
| Conflicts of interest | 18b | D;E | Declare any conflicts of interest and financial disclosures for all authors | Reported | Declarations. |
| Protocol | 18c | D;E | Indicate where the study protocol can be accessed or state that a protocol was not prepared | Reported | Section 7 and Declarations (analysis plan available on request). |
| Registration | 18d | D;E | Provide registration information for the study, or state that the study was not registered | Reported | Declarations (not registered). |
| Data sharing | 18e | D;E | Provide details of the availability of the study data | Reported | Declarations. |
| Code sharing | 18f | D;E | Provide details of the availability of the analytical code | Reported | Declarations (on request); Section 11. |
| **Patient and public involvement** | | | | | |
| Patient & public involvement | 19 | D;E | Provide details of any patient and public involvement during the design, conduct, reporting, interpretation, or dissemination of the study or state no involvement | Reported | Declarations (no involvement). |
| **Results** | | | | | |
| Participants | 20a | D;E | Describe the flow of participants through the study, including the number of participants with and without the outcome and, if applicable, a summary of the follow-up time | Reported | Section 8.1, Tables 14 and 15 (no diagram). |
| | 20b | D;E | Report the characteristics overall and, where applicable, for each data source or setting, including key dates, key predictors (including demographics), treatments received, sample size, number of outcome events, follow-up time, and amount of missing data. Report any differences across key demographic groups | Partly | Table 14 (stays per patient, time to next stay, marker measurement status, events). Demographics are given only as subgroup counts in the test set (Table 17); the amount of missing data and treatments are not reported. |
| | 20c | E | For model evaluation, show a comparison with the development data of the distribution of important predictors (demographics, predictors, and outcome) | Partly | Outcome counts by partition (Table 15); predictor distributions are not compared. |
| Model development | 21 | D;E | Specify the number of participants and outcome events in each analysis | Reported | Tables 14, 15 and 18. |
| Model specification | 22 | D | Provide details of the full prediction model to allow predictions in new individuals and to enable third-party evaluation and implementation, including any restrictions to access or re-use | Partly | Architectures and settings in Sections 4.5, 4.6, Appendix B and Section 7; trained models are not released. |
| Model performance | 23a | D;E | Report model performance estimates with confidence intervals, including for any key subgroups | Reported | Tables 3–5, 17 and 18; Figures 1 and 5. |
| | 23b | D;E | If examined, report results of any heterogeneity in model performance across clusters | Not applicable | Single centre. |
| Model updating | 24 | E | Report the results from any model updating, including the updated model and subsequent performance | Not applicable | No model was updated after evaluation. |
| **Discussion** | | | | | |
| Interpretation | 25 | D;E | Give an overall interpretation of the main results, including issues of fairness in the context of the objectives and previous studies | Partly | Section 9. Fairness is discussed only as missing subgroups (Ethics and Broader Impact). |
| Limitations | 26 | D;E | Discuss any limitations of the study and their effects on any biases, statistical uncertainty, and generalizability | Reported | Section 10. |

| Section / topic | Item | D/E | Checklist item | Status | Where reported / comment |
|---|---|---|---|---|---|
| Usability of the model in the context of current care | 27a | D | Describe how poor quality or unavailable input data should be assessed and handled when implementing the prediction model | Not applicable | The models are not intended for implementation (Ethics and Broader Impact). |
| | 27b | D | Specify whether users will be required to interact in the handling of the input data or use of the model, and what level of expertise is required of users | Not applicable | As for 27a. |
| | 27c | D;E | Discuss any next steps for future research, with a specific view to applicability and generalizability of the model | Reported | Sections 9 and 12 (external validation, a clinically validated measure of progression). |
